# ECG-Flow-HF: Artificial Intelligence Prediction of Heart Failure Incidence Using Electrocardiography

**DOI:** 10.64898/2026.11.30.26369259

**Authors:** Seyed Reza Mirjalili, Zahra Heidari Meybodi, Wanrong Yang, Koohyar Ahmadzadeh, Kyle Atlas, Yalin Zheng, Nathan D. Wong, Morteza Naghavi, Gregory Y.H Lip, Rajiv Sankaranarayanan

**Author notes:** Joint Senior Authors (Gregory Y.H Lip, Rajiv Sankaranarayanan). **Correspondence: Professor Gregory Y.H Lip MD FRCP (London Edinburgh Glasgow) DFM FACC FESC FEHRA:**; **Associate Professor Rajiv Sankaranarayanan PhD MBBS FRCP (Lon) FESC FHFA:**; Lower Lane, Liverpool L9 7AL; Twitter @DrRajivsankar.

## Abstract

**Background:** ECG has potential for AI-based heart failure (HF) prediction. Previous studies targeted reduced left ventricular ejection fraction or prevalent HF, relied mainly on hospital cohorts, and rarely evaluated incident HF phenotypes or benchmarked against natriuretic peptides and cardiac imaging in asymptomatic populations. We aimed to address these limitations.

**Method:** ECG-Flow-HF was developed on 938,380 ECGs from the Harvard-Emory-ECG-Database and externally validated in 6,736 cardiovascular disease-free Multi-Ethnic Study of Atherosclerosis (MESA) participants (Exam 1, 2000–2002; median follow-up 18.6 years; 483 events). Performance was compared with PREVENT-HF, ECG2HF, NT-proBNP, and cardiac-magnetic-resonance (CMR) measures. Changes in predicted risk (ΔECG-Flow-HF) among 4,451 participants with paired ECGs from Examinations 1 and 5 (2010–2012) were evaluated for incident HF over 9.6 years.

**Results:** In MESA, each 1-SD increase in the ECG-Flow-HF score was independently associated with incident HF after adjustment for PREVENT-HF components, NT-proBNP, and CMR measures (HR 1.85, 1.60–2.15). Ten-year AUROC was 0.82 (0.79–0.85) versus 0.80 for PREVENT-HF (p=0.49) and 0.79 for ECG2HF (p=0.01); AUPRC was 0.29 versus 0.18 and 0.19, respectively (both p*≤*0.001, 10-year-event-rate:4.3%). ECG-Flow-HF outperformed NT-proBNP (AUROC 0.82 vs. 0.77, p=0.03) and CMR measures (0.61–0.71; all p<0.001). Adding ECG-Flow-HF to PREVENT-HF improved reclassification (categorical-NRI 0.321, 0.230–0.407). Phenotype prediction accuracy ranged from 65–78%. Positive ΔECG-Flow-HF was associated with approximately twice the HF incidence of negative ΔECG-Flow-HF (6.3% vs. 2.9%).

**Conclusion:** ECG-Flow-HF predicted incident HF and its likely phenotype in a cardiovascular disease-free population, improving reclassification beyond PREVENT-HF. Interventional studies should evaluate whether AI based ECG-guided HF prevention can improve outcomes.

## Introduction

Heart failure (HF) is a major global health burden, affecting an estimated 55–64 million people worldwide(1), with prevalence ranging from 0.37% to 6% and incidence reaching roughly 460 per 100,000 person-years globally (about 3–5 per 1,000 person-years in Europe)(2,3). It accounts for 13.5% of all-cause mortality, corresponding to an estimated 8.3 million deaths annually(2), and costs health systems an estimated $108–284 billion each year(4,5). Given this scale of morbidity, mortality, and economic impact, prediction and prevention of HF are urgently needed.

Over the past decade, therapies such as sodium-glucose cotransporter-2 (SGLT2) inhibitors that prevent incident HF(6,7) have driven growing interest in risk-based HF prevention, reflected in the 2025 AHA scientific statement introducing the PREVENT-HF (Predicting Risk of Cardiovascular Disease Events–Heart Failure) equations and in targeted use of cardiac biomarkers (e.g., natriuretic peptides) and imaging for risk reclassification(7). Yet this approach remains at an early stage compared with similar efforts for atherosclerotic cardiovascular disease prevention, where risk equations and imaging biomarkers such as coronary artery calcium scoring have long guided statin therapy. Moreover, PREVENT-HF’s reliance on multiple data sources, laboratory, socioeconomic, physical examination, and self-reported variables, makes it more prone to missing data and measurement inconsistency than single-source risk estimators(8).

As a noninvasive, inexpensive, and widely available test, the electrocardiogram (ECG) has drawn growing interest as a single-source basis for AI-based HF prediction. This momentum was reflected in a 2026 AHA/ACC/ESC/WHF statement identifying AI-based ECG evaluation as a promising approach for HF screening(9). However, several limitations remain to be addressed. Many existing models were developed to detect current left ventricular ejection fraction (LVEF) or prevalent HF rather than to predict future incidence(10), and few distinguish risk of future HFrEF from HFpEF(10–13), when phenotype was considered at all, it typically reflected prevalent rather than incident disease(11,12,14,15). These models were also largely derived from hospital-based cohorts(16) and have not been evaluated for primary prevention in asymptomatic populations, limiting their real-world applicability(11,12,17,18). Performance has generally been modest(10,19), with HF events ascertained mainly through diagnosis codes, which are prone to misclassification, and no study has benchmarked ECG-based models against imaging features (e.g., cardiac chamber parameters) or blood-based biomarkers such as N-terminal pro-B-type natriuretic peptide (NT-proBNP)(11,13,18,20). Furthermore, no study has examined whether longitudinal changes in ECG-based risk correspond to changes in actual HF risk over time(20). Most models are classification-based rather than time-to-event(17), offering no indication of when risk might materialize. Finally, interpretability remains limited: it is often unclear which physiological features drive model predictions, and prior saliency-mapping approaches have highlighted ECG regions that are not typically considered clinically relevant.

To address these gaps, we developed ECG-Flow-HF, an AI-based model for predicting future HF and its likely subtype from routine ECGs. The model was built on a foundational architecture pretrained using self-supervised learning, designed to improve prediction of outcomes with low prevalence, which we then fine-tuned for incident HF and its subtypes using 938,380 ECGs. We then externally validated ECG-Flow-HF in a population-based cohort of individuals free of cardiovascular disease at baseline, with nearly 20 years of follow-up, and benchmarked its performance against PREVENT-HF, NT-proBNP, cardiac magnetic resonance imaging (CMR) structural and functional measures, and one of the most endorsed prior AI-ECG models for HF prediction(18). Finally, we evaluated whether combining ECG-Flow-HF with PREVENT-HF improves risk reclassification. To enhance clinical relevance, we further identified the ECG features most strongly associated with future HF risk and finally assessed whether changes in the model’s predicted risk over a 10-year period were associated with subsequent HF incidence.

## Methods

### Study Design and Data Sources

This was a retrospective, multi-site cohort study for model development with external validation in an independent prospective cohort. Model development, internal validation, and hold-out testing used the Harvard–Emory ECG Database (HEEDB)(21), a repository of approximately ten million 12-lead ECGs acquired during routine clinical care at Massachusetts General Hospital (Harvard site; ∼1.8 million patients) and Emory University Hospital (Emory site; ∼350,000 patients), with linked International Classification of Diseases (ICD)-9 and ICD-10 diagnostic codes. External validation was performed in the Multi-Ethnic Study of Atherosclerosis (MESA), a community-based prospective cohort of adults free of clinical cardiovascular disease at enrolment, using the resting 12-lead ECG obtained at the baseline examination (Exam 1, 2000–2002) and physician-adjudicated incident HF ascertained over a median of 18.6 years of follow-up(22). MESA was approved by the institutional review boards of each participating field center and the Coordinating Center, and all participants gave written informed consent. Reporting follows the TRIPOD+AI statement(23).

### Study Population and Outcome Definition

#### Internal dataset

HF cases were identified by the presence of at least one HF diagnostic code at either site: ICD-9 428.x and the hypertensive heart disease codes with HF (402.01, 402.11, 402.91, 404.01, 404.03, 404.11, 404.13, 404.91, 404.93), and ICD-10 I50.x, I11.0, I13.0, and I13.2. The index date was defined as the earliest recorded occurrence of any qualifying code. To ensure that the model learned pre-clinical rather than peri-diagnostic signal, ECGs were eligible only if acquired between 2-15 years before the index date; the 2-year blanking period excluded recordings obtained during the diagnostic work-up. Controls were patients with no HF code at any point in their record. Because controls have no diagnosis date, a pseudo-index date was defined as the date of the patient’s last ECG, and the identical 2-to-15-year eligibility window was applied relative to that date so that case and control ECGs were sampled from equivalent positions in the patient record. In both arms, patients were required to have an ECG record spanning at least 2 years and at least one eligible ECG. Applying these criteria yielded 39,157 HF cases (Harvard 30,360; Emory 8,797) with 503,453 eligible ECGs and a control pool of 578,914 patients. Controls were matched to cases within site by patient-level propensity-score matching using logistic regression on mean age at ECG acquisition, sex, race, and mean ECG acquisition year, with 1:5 nearest-neighbor matching and a caliper of 0.2 standard deviations of the logit propensity score. The matched cohort comprised 35,542 cases and 176,750 controls. For each case, up to 25 eligible ECGs were retained; for each control, up to five ECGs closest to the pseudo-index date were retained, giving 938,380 ECGs in total. The cohort was partitioned into training, validation, and test sets by a patient-level 70/15/15 split stratified by site and case status, with an explicit check that no patient appeared in more than one partition (training 657,611 ECGs; validation 140,543; test 140,226). Complete data on matching covariates, waveform files, and outcome labels were required; no imputation was performed. Sample size was determined by the number of eligible patients in the source database rather than a formal power calculation, as no established sample-size methodology exists for high-dimensional waveform models.

HF subtype labels were derived for a secondary prediction task. Patients whose HF coding included systolic HF (ICD-10 I50.2x; ICD-9 428.2x) but not diastolic HF were labelled as reduced-ejection-fraction (HFrEF) phenotype, and those coded for diastolic HF (I50.3x; 428.3x) but not systolic HF as preserved-ejection-fraction (HFpEF) phenotype (9,184 and 11,001 patients in the matched cohort, respectively). Patients coded for both, for combined HF only, or for unspecified HF only and all controls carried no subtype label, and their subtype loss contribution was masked during training. We note explicitly that these ICD-based labels are proxies for the echocardiographic phenotype; the external validation therefore tests the subtype output against measured LVEF rather than against codes.

#### External validation dataset

Of the 6,814 participants enrolled in MESA, 49 were excluded because no ECG was available from the baseline examination, 29 because incident HF status or follow-up time was unavailable. No participant had clinical HF at enrolment, as freedom from cardiovascular disease was an inclusion criterion of the parent study, so no exclusion for prevalent HF was required. The final external validation cohort comprised 6,736 participants, among whom 483 developed HF over a median follow-up of 18.6 years (maximum 20.9 years).

Incident HF was ascertained through the MESA surveillance program. Participants were interviewed by telephone at intervals of 9 to 12 months to identify interim hospital admissions, outpatient cardiovascular diagnoses, and deaths, and supporting medical records were retrieved for 98% of reported cardiovascular hospitalizations and 95% of outpatient events. Records suggesting HF were screened by trained abstractors and then adjudicated independently by two physicians, who assigned an onset date and classified each event as definite, probable, or absent, with disagreements resolved by consensus. Definite HF required, in addition to a physician diagnosis, objective evidence such as pulmonary congestion on chest radiography, ventricular enlargement, reduced left-ventricular systolic function, or echocardiographic diastolic dysfunction. Both definite and probable events were treated as outcomes in the present analysis. For HF subtype, LVEF at the time of HF diagnosis was used. In this study, an LVEF *≥*50% was classified as HF with preserved (HFpEF), whereas an LVEF <50% was classified as HFrEF.

### ECG Preprocessing and Cross-Cohort Harmonization

A shared, fixed preprocessing pipeline was applied identically to every recording in every cohort, without any statistics estimated from the data. Waveforms were resampled to 500 Hz by fast-Fourier-transform resampling to 5,000 samples per lead, and the eight independent leads (I, II, V1–V6) were retained, the remaining four being linear combinations of leads I and II. To harmonize sources by physics rather than by data-derived scaling, all recordings were first converted to physical microvolts using the device gain documented in each file’s metadata, then filtered with a fixed fourth-order zero-phase Butterworth band-pass of 0.5–40 Hz and finally divided by a fixed constant of 1,000 (so that 1 mV corresponds to 1.0). This procedure preserves absolute voltage, which is itself clinically informative in HF. Because gains are device constants, the filter is fixed, and the scale is constant, no information from validation, test, or MESA data can enter the transform, and the harmonization is free of leakage by construction.

### Model Architecture and Training

The model was built on ECGFlow(24), a one-dimensional vision transformer (patch size 50, embedding dimension 800, 12 blocks; 92.7 million parameters) pretrained as a masked autoencoder on 800,035 unlabeled 12-lead ECGs from MIMIC-IV-ECG(25). The encoder’s 800-dimensional pooled representation fed two task-specific heads: a survival head (linear, 800*→*15) producing one hazard logit per yearly interval, and a subtype head (linear, 800*→*1) producing an HFrEF-phenotype logit. The joint loss was the discrete-time survival negative log-likelihood plus 0.4 times a binary cross-entropy on the subtype logit, the latter evaluated only on observations with a subtype label. The patch-embedding layer and the first eight transformer blocks were frozen, leaving the upper four blocks and both heads trainable (30.9 million parameters, 33.3%). The model was optimized with AdamW (peak learning rate 3*×*10*^−^*^5^, weight decay 10*^−^*^4^) under a one-cycle schedule with 10% warm-up, batch size 128, and bfloat16 mixed precision, for eight epochs. Validation Harrell’s C-index was computed after each epoch, and the best-performing checkpoint (epoch 7) was retained.

### Model’s Output Exploration

To show which ECG features ECG-Flow-HF responds to, we changed real ECGs in known ways and recorded how the model output changed; the model itself was not altered. First, without using the model, we averaged the heartbeats of each 10-second ECG into one representative beat and calculated, lead by lead, the average difference between the two groups, adjusted for age and sex; this difference is the ECG pattern that separated participants who later developed HF from those who did not. Standard intervals and amplitudes were also measured on the averaged beat and compared between the groups after adjustment for age, sex and heart rate. Second, we added this pattern to every beat of the ECGs of 600 randomly selected HF-free participants, at one quarter, one half, once and twice its real size, as a whole and separately for its P-wave and PR, QRS and ST–T parts, and we subtracted it from the ECGs of the participants who developed HF. To test whether the model responds to this particular pattern or to any disturbance of the ECG, we also added three comparison patterns of the same size (the pattern with its sign reversed, placed in the wrong leads, or reversed in time) and random noise. Third, we changed one feature at a time in the same 600 ECGs: QRS duration, T-wave amplitude (the ST segment and T wave together, in all leads and in separate lead groups), T-wave timing, P-wave amplitude, frontal QRS axis and QRS voltage. The same steps were applied to the subtype output, using the average difference between participants with HFrEF and HFpEF at diagnosis. Each change in model output is expressed as a percentage of the difference in mean predicted 10-year risk between participants who developed HF and those who did not: 0% means no change, and 100% means that the ECG of an HF-free participant was scored, on average, like that of a participant who developed HF. For the subtype output, the reference was the difference in mean predicted HFrEF-phenotype probability between participants with HFrEF and HFpEF.

### Statistical Analysis

Analyses were performed in Python 3.11 on Biodata Catalyst secure servers. Baseline characteristics were compared between cases and controls with the t-test or Mann–Whitney U test for continuous variables and the *χ*^2^ or Fisher’s exact test for categorical variables. Two-sided *p* < 0.05 was considered statistically significant.

#### Internal Validation

Internal validation used the held-out HEEDB test partition (15%). ECG-level outputs were aggregated to the patient level by averaging predicted cumulative risk (and subtype probability) across each patient’s ECGs. Discrimination of the survival output was assessed by Harrell’s C-index over the full follow-up and by time-dependent AUROC and AUPRC at 5, 10, and 15 years, defining positives as patients with HF by the horizon and negatives as those still event-free at the horizon. The subtype output was evaluated by AUROC for discriminating against ICD-defined HFrEF from HFpEF among subtype-labelled patients. Confidence intervals were obtained by 2,000 bootstrap resamples.

#### External Validation in MESA

The locked model was applied to MESA without any refitting, or site adaptation. MESA baseline ECGs were parsed from GE MUSE XML, using the 10-second rhythm strip and the eight physically stored leads (I, II, V1–V6), and passed through the identical harmonization pipeline with the MESA gain of 4.88 µV per unit. The validation cohort comprised 6,736 participants with 483 incident HF events (7.2%); at the 10-year horizon there were 240 events, 5,329 participants event-free beyond 10 years, and 1,167 censored before 10 years. Discrimination was quantified by Harrell’s C-index over all follow-up and by AUROC and AUPRC at 10 years, with 2,000-sample bootstrap confidence intervals. The primary comparator was the American Heart Association PREVENT-HF 10-year equation (base version). It is important to note that MESA contributed to the development of PREVENT-HF; therefore, its performance in the MESA cohort may be optimistically estimated due to the inclusion of MESA participants in the model development dataset(8). The secondary comparator was ECG2HF(18), a published ECG-based HF survival model. Both scored on the same participants; paired differences in AUROC were tested with the DeLong method. The association of the ECG-derived risk with incident HF was estimated with Cox proportional-hazards models per standard-deviation (SD) increment, with progressive adjustment for age and sex (model 1); additionally total and high density lipoprotein cholesterol (HDL-C), systolic blood pressure (SBP), diabetes, current smoking, estimated glomerular filtration rate (eGFR), body-mass index (BMI), and antihypertensive and lipid-lowering medication (model 2, the PREVENT-HF components); and additionally log-transformed NT-proBNP and MRI evaluated LVEF, LV mass and end-diastolic volume (model 3, in the imaging subset).

Linearity of the association was assessed with restricted cubic splines (four knots) and a likelihood-ratio test against the linear term. In sensitivity analyses, the Cox models were further adjusted for education, health insurance and income. Selection into the analytic cohort was examined by comparing included and excluded participants and by repeating the analyses with stabilized inverse-probability-of-selection weights, and censoring before 10 years was addressed with inverse-probability-of-censoring weights. ECG-Flow-HF was also compared with conventional ECG measures (intervals, voltages, Novacode and Minnesota-code left ventricular hypertrophy, axis deviation, and Q-wave, ST–T and P-wave abnormalities) and with a cross-validated model combining them.

The subtype output from baseline ECGs was validated against measured LVEF at the time of HF diagnosis among the MESA participants who developed HF and had an LVEF recorded at diagnosis (374 of 483; 77.4%). Because LVEF measurements near the diagnostic threshold are subject to measurement variability, classification accuracy, was additionally evaluated by considering LVEF measurement variability within *±*9 percentage points of the 50% threshold(26,27).

In a secondary analysis, resting ECGs acquired at MESA Examination 5 (2010–2012; n = 4,451) were scored with the identical pipeline, and the change in predicted risk between Examination 1 and Examination 5 was related to subsequent incident HF using the same discrimination and time-to-event framework, with follow-up measured from Examination 5.

Because the model was developed using a 1:5 propensity-score-matched case–control design, in a hospital-based data, its predicted score were suitable for ranking individuals and assessing discrimination but did not represent meaningful absolute risks. Therefore, to enable the use of the model for HF risk estimation in a cardiovascular disease–free population and for categorizing individuals into low to high-risk groups, model recalibration was performed in the MESA cohort after completing the prespecified association and discrimination analyses described above. Absolute risk estimates were recalibrated by re-estimating the baseline risk and the calibration slope in MESA on the complementary log–log scale. Recalibration parameters were derived using five-fold cross-validation within MESA, so that all recalibrated risks and calibration statistics were obtained from out-of-fold predictions. Calibration was summarized by the ratio of observed to expected risk, the calibration slope and the integrated calibration index. Incremental value over PREVENT-HF was assessed by comparing two models that were fitted in MESA in the same way: PREVENT-HF alone, recalibrated in MESA in the same way as ECG-Flow-HF (base model), and PREVENT-HF combined with ECG-Flow-HF (extended model). Both were Cox models on the complementary log–log scale, and the 10-year risks from both were out-of-fold predictions from the same five folds. The categorical net reclassification improvement (NRI) was calculated with prespecified risk categories (<5%, 5–7.5%, 7.5–20% and *≥*20%) in participants whose HF status at 10 years was known, with 95% confidence intervals from 1,000 bootstrap resamples, and was tested against 5,000 permutations of the ECG-Flow-HF score. Clinical utility was evaluated by decision-curve analysis at 10 years. For a like-for-like comparison, ECG-Flow-HF, PREVENT-HF and ECG2HF were each recalibrated in MESA in the same way; in a sensitivity analysis, PREVENT-HF and ECG2HF were used as published.

## Results

### Study populations

The development cohort comprised 212,292 patients contributing 938,380 ECGs from the HEEDB, which were partitioned at the patient level into training (n = 148,603), validation (n = 31,842), and held-out test (n = 31,847) sets (**Table S1**). The three partitions were well balanced with respect to age, sex, number of ECGs per patient, and interval from ECG acquisition to the index date. The distributions of HF subtype and pre-index comorbidities, including hypertension, coronary artery disease, atrial fibrillation or flutter (AF), type 2 diabetes, and chronic kidney disease, did not differ significantly across the partitions (all p >0.05).

### External validation cohort

The external validation cohort comprised 6,736 MESA participants free of clinical cardiovascular disease at enrolment, of whom 483 developed HF during follow-up **(Table 1)**. A comparison of included and excluded participants is provided in **Table S2**. Participants who developed HF were older, more often male, and had higher BMI, waist-to-hip ratio, SBP, and resting heart rate, together with a substantially higher prevalence of diabetes and antihypertensive treatment (all p *≤* 0.007). Their laboratory profile showed higher glucose and creatinine and lower estimated GFR, and NT-proBNP was about two-fold higher, whereas total and low-density lipoprotein cholesterol (LDL-C) were marginally lower. On CMR imaging, available in 73.4% of the cohort, those with incident HF had greater end-diastolic volume (LVEDV) and lower LVEF (all p < 0.001). Both benchmark estimators (PREVENT-HF and ECG2HF) were higher in participants who developed HF, and missing data were infrequent (*≤* 1.6%) for all variables other than NT-proBNP (17.9%) and imaging (26.6%).

**Table 1:** Baseline Characteristics of The External Validation Cohort (MESA).

| Characteristic | Total population<br>(N = 6,736) | No HF incidence<br>(N = 6,253) | HF incidence<br>(N = 483) | p value | Missing,<br>n (%) |
|---|---|---|---|---|---|
| **Demographics and anthropometry** |  |  |  |  |  |
| Age, years | 62.15 ± 10.24 | 61.72 ± 10.21 | 67.68 ± 8.86 | <0.001 | 0 (0.0%) |
| Male sex | 47.2% | 46.6% | 55.5% | <0.001 | 0 (0.0%) |
| Body mass index, kg/m<sup>2</sup> | 28.33 ± 5.43 | 28.22 ± 5.40 | 29.82 ± 5.70 | <0.001 | 0 (0.0%) |
| Waist-to-hip ratio | 0.93 ± 0.08 | 0.93 ± 0.08 | 0.96 ± 0.08 | <0.001 | 1 (0.0%) |
| **Race and ethnicity** |  |  |  |  |  |
| White | 38.3% | 38.1% | 41.0% | 0.225 | 0 (0.0%) |
| Chinese American | 11.9% | 12.3% | 6.8% | <0.001 | 0 (0.0%) |
| Black, non-Hispanic | 27.7% | 27.4% | 31.7% | 0.051 | 0 (0.0%) |
| Hispanic | 22.1% | 22.2% | 20.5% | 0.422 | 0 (0.0%) |
| **Lifestyle** |  |  |  |  |  |
| Smoking | 13.1% | 13.1% | 13.0% | 1.000 | 0 (0.0%) |
| Alcohol use | 79.5% | 79.4% | 81.5% | 0.282 | 20 (0.3%) |
| **Clinical measurements** |  |  |  |  |  |
| Systolic blood pressure, mmHg | 126.63 ± 21.49 | 125.86 ± 21.21 | 136.55 ± 22.58 | <0.001 | 3 (0.0%) |
| Diastolic blood pressure, mmHg | 71.93 ± 10.27 | 71.84 ± 10.19 | 73.17 ± 11.20 | 0.012 | 3 (0.0%) |
| Resting heart rate, beats/min | 63.12 ± 9.64 | 63.03 ± 9.60 | 64.31 ± 10.05 | 0.007 | 0 (0.0%) |
| **Medical history and medication** |  |  |  |  |  |
| Diabetes at baseline | 12.6% | 11.6% | 25.5% | <0.001 | 24 (0.4%) |
| Diabetes Medication | 10.0% | 9.1% | 21.6% | <0.001 | 24 (0.4%) |
| Antihypertensive medication | 37.2% | 35.5% | 58.7% | <0.001 | 3 (0.0%) |
| Lipid-lowering medication | 16.1% | 15.6% | 21.4% | 0.001 | 3 (0.0%) |
| **Laboratory measurements** |  |  |  |  |  |
| Glucose, mg/dL | 97.38 ± 30.32 | 96.69 ± 29.26 | 106.19 ± 40.71 | <0.001 | 25 (0.4%) |
| Total cholesterol, mg/dL | 194.17 ± 35.76 | 194.51 ± 35.83 | 189.89 ± 34.57 | 0.005 | 23 (0.3%) |
| LDL cholesterol, mg/dL | 117.23 ± 31.49 | 117.51 ± 31.46 | 113.58 ± 31.72 | 0.009 | 111 (1.6%) |
| HDL cholesterol, mg/dL | 50.99 ± 14.83 | 51.14 ± 14.89 | 49.06 ± 13.97 | 0.002 | 26 (0.4%) |
| Triglycerides, mg/dL | 111.00 [78.00-161.00] | 110.00 [77.00-160.00] | 122.50 [82.00-169.75] | 0.007 | 23 (0.3%) |
| Creatinine, mg/dL | 0.96 ± 0.29 | 0.95 ± 0.26 | 1.03 ± 0.47 | <0.001 | 25 (0.4%) |
| Estimated GFR, mL/min/1.73 m<sup>2</sup> | 78.05 ± 16.35 | 78.45 ± 16.12 | 72.81 ± 18.30 | <0.001 | 25 (0.4%) |
| N-Terminal Brain Natriuretic peptide, pg/mL | 54.40 [24.02-112.30] | 51.83 [22.95-106.78] | 109.40 [53.11-233.20] | <0.001 | 1,203 (17.9%) |
| **Cardiac Magnetic Resonance Imaging** |  |  |  |  |  |
| LV end-diastolic volume, mL | 126.34 ± 31.52 | 125.50 ± 30.61 | 138.44 ± 40.67 | <0.001 | 1,790 (26.6%) |
| LV ejection fraction, % | 69.03 ± 7.41 | 69.24 ± 7.15 | 66.10 ± 10.11 | <0.001 | 1,790 (26.6%) |
| **Risk scores and model outputs** |  |  |  |  |  |
| PREVENT 10-year heart failure risk | 0.07 ± 0.07 | 0.07 ± 0.06 | 0.12 ± 0.08 | <0.001 | 30 (0.4%) |
| ECG2HF 10-year heart failure risk | 0.05 ± 0.07 | 0.04 ± 0.06 | 0.10 ± 0.11 | <0.001 | 0 (0.0%) |

Values are mean ± SD, median [IQR], or %. P values compare participants with and without incident heart failure and are from the two-sample t-test (age, body mass index, waist-to-hip ratio, blood pressure, heart rate, lipids, glucose, creatinine, estimated GFR, imaging measurements, and model outputs), the Mann–Whitney U test (triglycerides and natriuretic peptide), and the *χ*<sup>2</sup> test (all categorical variables). Missing data are reported for the total population; percentages in the group columns are calculated among participants with non-missing data.
GFR, glomerular filtration rate; HDL, high-density lipoprotein; IQR, interquartile range; LDL, low-density lipoprotein; LV, left ventricular; SD, standard deviation.

### Discrimination in the internal test set

In the held-out internal test set (31,847 patients, 140,226 ECGs), ECG-Flow-HF predicted incident HF with a patient-level Harrell C-index of 0.707 (95% CI, 0.697–0.715) and time-dependent areas under the receiver operating characteristic curve (AUROC) of 0.810 (0.801–0.820), 0.839 (0.826–0.853) and 0.842 (0.796–0.885) at 5, 10 and 15 years, with closely similar ECG-level estimates (C-index 0.713 [0.710–0.715]; 10-year AUROC 0.858 [0.853–0.862]) (**Table S3**). The subtype output separated code-defined HFrEF from HFpEF phenotypes with an AUROC of 0.768 at both the patient (0.751–0.785) and ECG (0.763–0.773) level.

### Correlates of the ECG-Flow-HF score in MESA

In MESA, the predicted 10-year score was most strongly associated with age (|r| =0.39), SBP (|r| =0.34), NT-proBNP (|r|=0.33), while showing only a weak association with baseline LVEF (|r| = 0.08). In contrast, the subtype-prediction output showed a stronger correlation with baseline LVEF (|r| = 0.36) and an even stronger correlation with LVEF measured at the time of HF incidence (|r| = 0.38).

### Association of baseline ECG-Flow-HF score with incident heart failure

The association was linear across the range of the score (P for non-linearity 0.73 in the unadjusted model, 0.61 in Model 1 and 0.49 in Model 2; **Figure S1**). Each 1-SD higher baseline ECG-Flow-HF score was associated with an almost threefold higher hazard of incident HF (hazard ratio [HR] 2.85, 95% CI 2.62–3.10; p < 0.001; model C-index 0.784) (**Table 2, Panel A**). The association was attenuated but remained strong after adjustment for age and sex (HR 2.50, 2.28–2.73; C-index 0.811) and after further adjustment for the PREVENT-HF components (HR 2.23, 2.03–2.46; C-index 0.825). In the imaging subset (n = 4,104; 257 events), the score retained an independent association after additional adjustment for NT-proBNP and CMR–derived LVEF, LV mass and LVEDV (HR 1.85, 1.60–2.15; p < 0.001), with the fully adjusted model reaching a C-index of 0.854. The association was unchanged after further adjustment for education, health insurance and income (Model 2 HR 2.23, 2.02–2.46; **Table S4**) and after inverse probability weighting for exclusions (Model 2 HR 2.23, 2.00–2.49; **Table S5**).

**Table 2:** ECG-Flow-HF predicted risk and incident heart failure in external cohort (MESA).

| **Model** | **Participants<br>(n)** | **Events<br>(n)** | **HR per 1 SD<br>(95% CI)** | **p value** | **C-index** |
|---|---|---|---|---|---|
| ***Panel A. Baseline ECG-Flow-HF 10-year score (MESA Exam 1)*** |  |  |  |  |  |
| Unadjusted | 6,736 | 483 | 2.85 (2.62–3.10) | <0.001 | 0.784 |
| Model 1 | 6,736 | 483 | 2.50 (2.28–2.73) | <0.001 | 0.811 |
| Model 2 | 6,700 | 481 | 2.23 (2.03–2.46) | <0.001 | 0.825 |
| Model 3 | 4,104 | 257 | 1.85 (1.60–2.15) | <0.001 | 0.854 |
| ***Panel B. Change in ECG-Flow-HF score between Exam 1 and Exam 5*** |  |  |  |  |  |
| Unadjusted | 4,451 | 208 | 1.77 (1.56–2.00) | <0.001 | 0.668 |
| Model 1 | 4,451 | 208 | 1.55 (1.36–1.77) | <0.001 | 0.762 |
| Model 2 | 4,347 | 198 | 1.49 (1.31–1.71) | <0.001 | 0.799 |

Hazard ratios are expressed per 1 standard deviation higher exposure and were estimated with Cox proportional hazards regression. Both exposures were modelled on the original scale; neither was transformed. The concordance statistic refers to the fitted model as a whole and not to the exposure alone. Models were fitted on complete cases.
Panel A covariates: Model 1: age and sex. Model 2: Model 1 plus total cholesterol, HDL cholesterol, systolic blood pressure, diabetes, current smoking, estimated glomerular filtration rate, body mass index, antihypertensive medication and lipid-lowering medication. Model 3: Model 2 plus log-transformed N-Terminal brain natriuretic peptide, left ventricular ejection fraction, left ventricular mass and left ventricular end-diastolic volume from cardiac magnetic resonance imaging.
Panel B covariates: Model 1: age at Exam 5 and sex. Model 2: Model 1 plus total cholesterol, HDL cholesterol, lipid-lowering medication, pulse pressure, antihypertensive medication, current smoking, glycated hemoglobin, body mass index and waist circumference, all measured at Exam 5.
CI, confidence interval; ECG, electrocardiogram; HDL, high-density lipoprotein; HR, hazard ratio.

### Change in ECG-Flow-HF score between Examination 1 and Examination 5

Among 4,451 participants rescored at Examination 5, each 1-SD increase in the ΔECG-Flow-HF score between Examination 1 and Examination 5 was associated with a higher hazard of subsequent HF (unadjusted HR 1.77, 95% CI 1.56–2.00; p < 0.001), an association that persisted after adjustment for age and sex at Examination 5 (HR 1.55, 1.36–1.77) and for the concurrent risk-factor panel (HR 1.49, 1.31–1.71; both p < 0.001) (**Table 2, Panel B**).

Over a median 9.6 years of follow-up, 208 participants developed HF. Cumulative incidence at 10 years was 2.9% among the 1,264 participants whose predicted ECG-Flow-HF risk decreased between examinations (31 events; 2.7 per 1000 person-years) and 6.3% among the 3,187 whose risk was unchanged or increased (177 events; 6.5 per 1000 person-years; log-rank P < .001) (**Figure S2**). In addition, our exploratory analysis showed that participants with an increase in ECG-Flow-HF risk over the 10-year period had greater increases in blood pressure and urinary albumin levels than those whose ECG-Flow-HF risk decreased (**Table S6**).

### Comparison with natriuretic peptide and cardiac magnetic resonance measures

Among 3,443 participants with complete NT-proBNP and CMR data (127 HF events within 10 years; event prevalence 0.037), ECG-Flow-HF discriminated 10-year HF better than any individual blood-based or imaging marker, with an AUROC of 0.820 (95% CI, 0.78–0.86) versus 0.766 (0.72–0.81) for NT-proBNP, 0.709 (0.66–0.76) for LV mass, 0.625 (0.57–0.68) for LV end-systolic volume, 0.623 (0.57–0.68) for LVEDV and 0.605 (0.55–0.66) for baseline LVEF (**Figure 1**). All pairwise differences favored the model on DeLong testing for correlated curves: ΔAUC 0.054 versus NT-proBNP (Holm-adjusted p = 0.030), 0.111 versus LV mass (adjusted p < 0.001) and 0.195 to 0.215 versus the three chamber measures (all adjusted p < 0.001). The margin was wider in the precision–recall domain, where the AUPRC was 0.267 for ECG-Flow-HF against 0.205 for NT-proBNP, 0.151 for LV end-systolic volume, 0.141 for LV mass, 0.122 for LVEF and 0.103 for LVEDV each referenced to the 0.037 precision expected of an uninformative marker.

**Figure 1:**
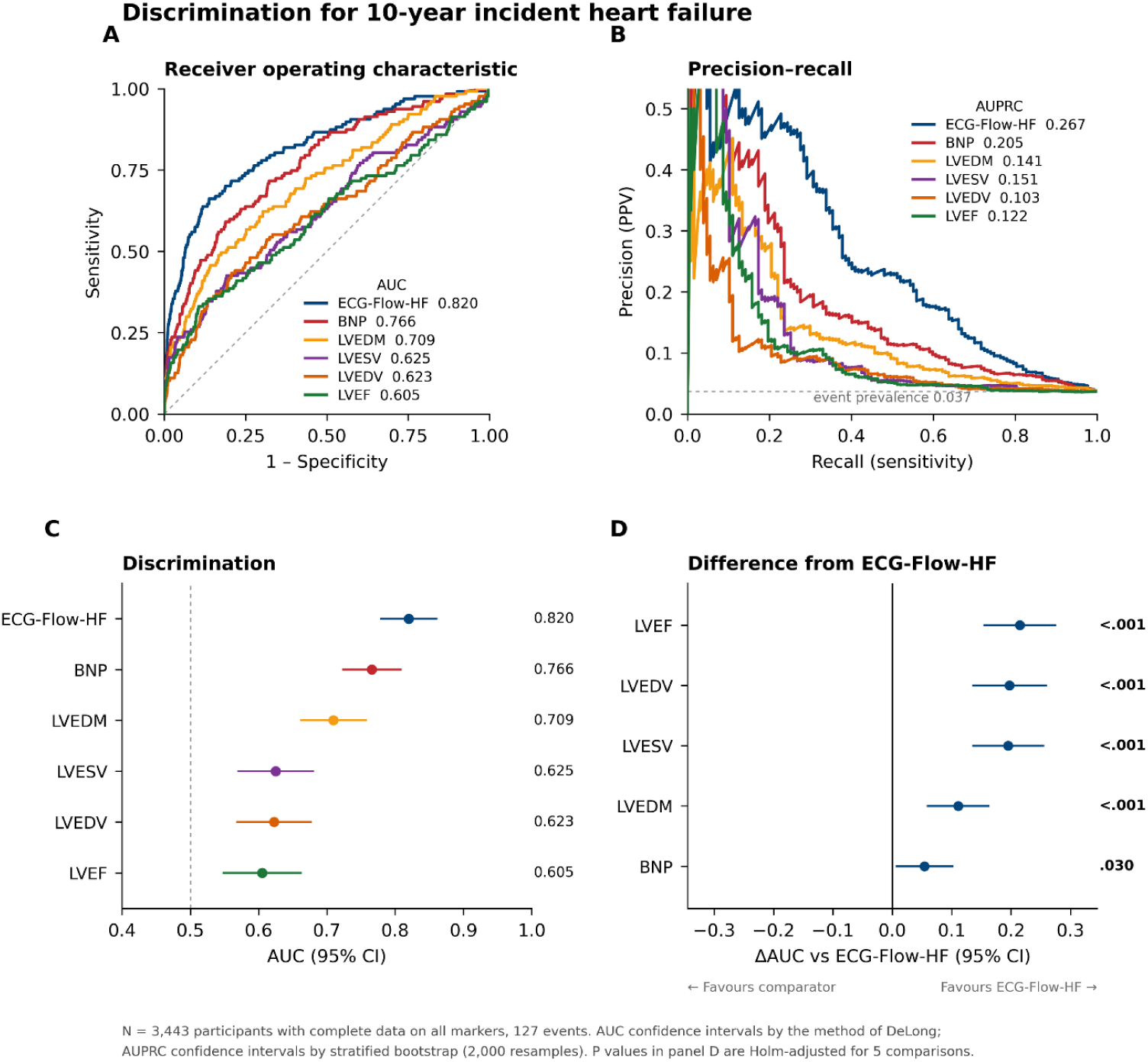
Comparison of the Discrimination of ECG-Flow-HF for 10-Year Heart Failure with Cardiac Magnetic Resonance Imaging and N-Terminal Pro–B-Type Natriuretic Peptide. Analyses include 3,443 participants in MESA with 127 heart failure events within 10 years (event prevalence 0.037 in this complete-case set) A, Receiver operating characteristic curves for ECG-Flow-HF and five comparators at baseline for prediction of heart failure incidence: N-Terminal pro B-type natriuretic peptide (NT-proBNP; BNP in the figure), left ventricular end-diastolic mass (LVEDM), left ventricular end-systolic volume (LVESV), left ventricular end-diastolic volume (LVEDV) and left ventricular ejection fraction (LVEF). B, Precision–recall curves for the same markers; the horizontal dashed line marks the event prevalence of 0.037, the precision expected of an uninformative marker. C, Area under the receiver operating characteristic curve with 95% confidence intervals, with a vertical reference line at 0.50. D, Difference in area under the curve between each comparator and ECG-Flow-HF, estimated by DeLong’s method for correlated curves, with 95% confidence intervals and p values adjusted across the five comparisons by the Holm–Bonferroni procedure; positive differences favor ECG-Flow-HF.

### Comparison with PREVENT-HF and ECG2HF

Of the 5,569 participants whose HF status at 10 years was known (1,167 were censored earlier), the 5,549 with all three risk estimates were included in this comparison (240 HF events within 10 years; event prevalence 0.043). ECG-Flow-HF achieved an AUROC of 0.816 (95% CI, 0.786–0.846), compared with 0.804 (0.777–0.830) for PREVENT-HF and 0.786 (0.757–0.815) for ECG2HF (**Figure 2**). ECG-Flow-HF discriminated significantly better than ECG2HF (ΔAUC 0.030, 95% CI 0.008–0.051; Holm-adjusted p = 0.013), whereas the difference from PREVENT-HF did not reach statistical significance (ΔAUC 0.012, *−*0.023 to 0.047; adjusted p = 0.49). For AUPRC which is more sensitive than AUROC to performance when events are rare, differences were larger, significant and consistent in the precision–recall domain, where AUPRC was 0.288 (0.236–0.349) for ECG-Flow-HF versus 0.195 (0.158–0.246) for ECG2HF (difference 0.093, 95% CI 0.050–0.134; adjusted p < 0.001) and 0.183 (0.151–0.230) for PREVENT-HF (difference 0.105, 95% CI 0.042–0.169; adjusted p = 0.001) (**Figure 2**). Discrimination was stable across prespecified subgroups: C-indexes ranged from 0.731 to 0.791 across age strata, 0.776 to 0.792 across sex and 0.728 to 0.808 across race and ethnicity (**Figure S3**). ECG-Flow-HF also discriminated better than each of 13 conventional ECG measures and than a cross-validated model combining 12 of them (10-year AUC 0.814 versus 0.701; p < 0.001; **Table S7**). The 10-year AUROC was essentially unchanged with inverse-probability-of-censoring weights (0.813 versus 0.816 unweighted; **Table S5**). In decision-curve analysis with all three estimators recalibrated in MESA in the same way, ECG-Flow-HF had the highest net benefit at threshold probabilities from 3% to 30% (**Figure 2C; Table S8**). Its net benefit exceeded that of PREVENT-HF by 0.0052 (95% CI 0.0017–0.0084) at the 7.5% threshold and by 0.0051 (0.0021–0.0085) at the 20% threshold, and that of ECG2HF by 0.0041 (0.0017–0.0066) and 0.0036 (0.0011–0.0064); at the 5% threshold the difference from PREVENT-HF was not significant (0.0015, *−*0.0017 to 0.0042). A difference of 0.005 corresponds to five more participants per 1,000 correctly classified as high risk with no increase in false positives. Differences were larger when PREVENT-HF and ECG2HF were used as published (Figure S4).

**Figure 2:**
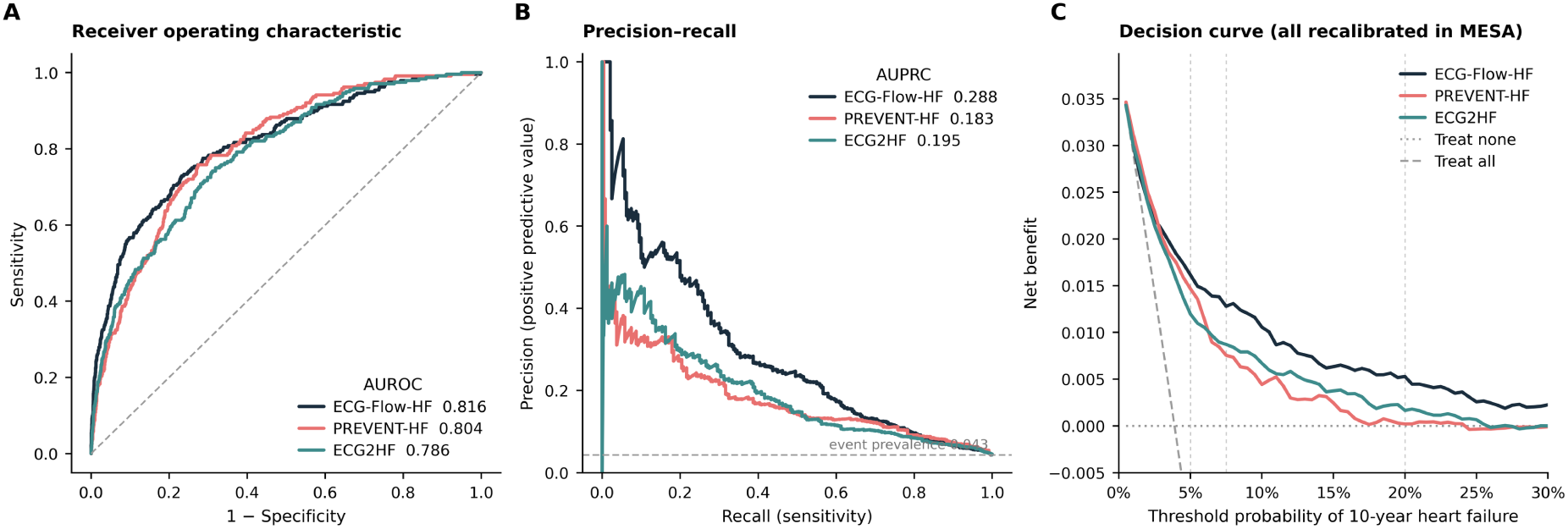
Comparison of the Discrimination and Net Benefit of ECG-Flow-HF for 10-Year Heart Failure with PREVENT-HF, and ECG2HF. Panels A and B include 5,549 participants in MESA with 240 heart failure events within 10 years (event prevalence 0.043). **A**, Receiver operating characteristic curves. The area under the curve (AUC) was 0.816 (95% CI, 0.786–0.846) for ECG-Flow-HF, 0.804 (95% CI, 0.777–0.830) for PREVENT-HF and 0.786 (95% CI, 0.757–0.815) for ECG2HF; the diagonal dashed line indicates chance discrimination. In pairwise comparisons by DeLong’s test for correlated curves, ECG-Flow-HF discriminated better than ECG2HF (difference in AUC, 0.030; 95% CI, 0.008 to 0.051; P = .007; Holm-adjusted P = .013), whereas the difference from PREVENT-HF was not significant for AUC (0.012; 95% CI, *−*0.023 to 0.047; P = .49; adjusted P = .49). **B**, Precision–recall curves. The area under the precision–recall curve (AUPRC) was 0.288 (95% CI, 0.236–0.349) for ECG-Flow-HF, 0.195 (95% CI, 0.158–0.246) for ECG2HF and 0.183 (95% CI, 0.151–0.230) for PREVENT-HF; the horizontal dashed line marks the event prevalence, the value expected of an uninformative model. AUPRC is more sensitive than the AUC to performance among the highest-risk predictions when events are rare. ECG-Flow-HF had higher AUPRC than both ECG2HF (difference, 0.093; 95% CI, 0.050–0.134; adjusted P < .001) and PREVENT-HF (difference 0.105; 95% CI, 0.042–0.169; adjusted P = .001). C, Decision curves at 10 years in the 6,706 participants with all three estimators (Kaplan–Meier 10-year incidence of heart failure 3.9%). ECG-Flow-HF, PREVENT-HF and ECG2HF were each recalibrated in MESA in the same way (baseline risk and slope re-estimated; out-of-fold predictions from five-fold cross-validation). Net benefit is plotted against the threshold probability; dashed and dotted grey lines show the treat-all and treat-none strategies, and vertical lines mark the 5%, 7.5% and 20% thresholds. P values were adjusted for multiple comparisons by the Holm method within each family of comparisons.

### Prediction of the future heart failure phenotype

Among the 374 MESA participants who developed HF and had an LVEF recorded at the time of diagnosis, the ECG-Flow-HF subtype output was inversely correlated with the measured LVEF at the time of HF diagnosis (Spearman *ρ* = *−*0.381; p < 0.001). Treating the recorded LVEF as exact, the conservative lower bound, the phenotype was assigned correctly in 244 of 374 cases (65.2%, 60.3–69.9). Because reported inter-observer variability of echocardiographic LVEF spans *±*9 percentage points, the reference label is itself uncertain for cases close to the 50% cut-off; allowing for this, accuracy rose to 77.8% (73.3–81.7) within *±*9 points (**Figure 3**).

**Figure 3:**
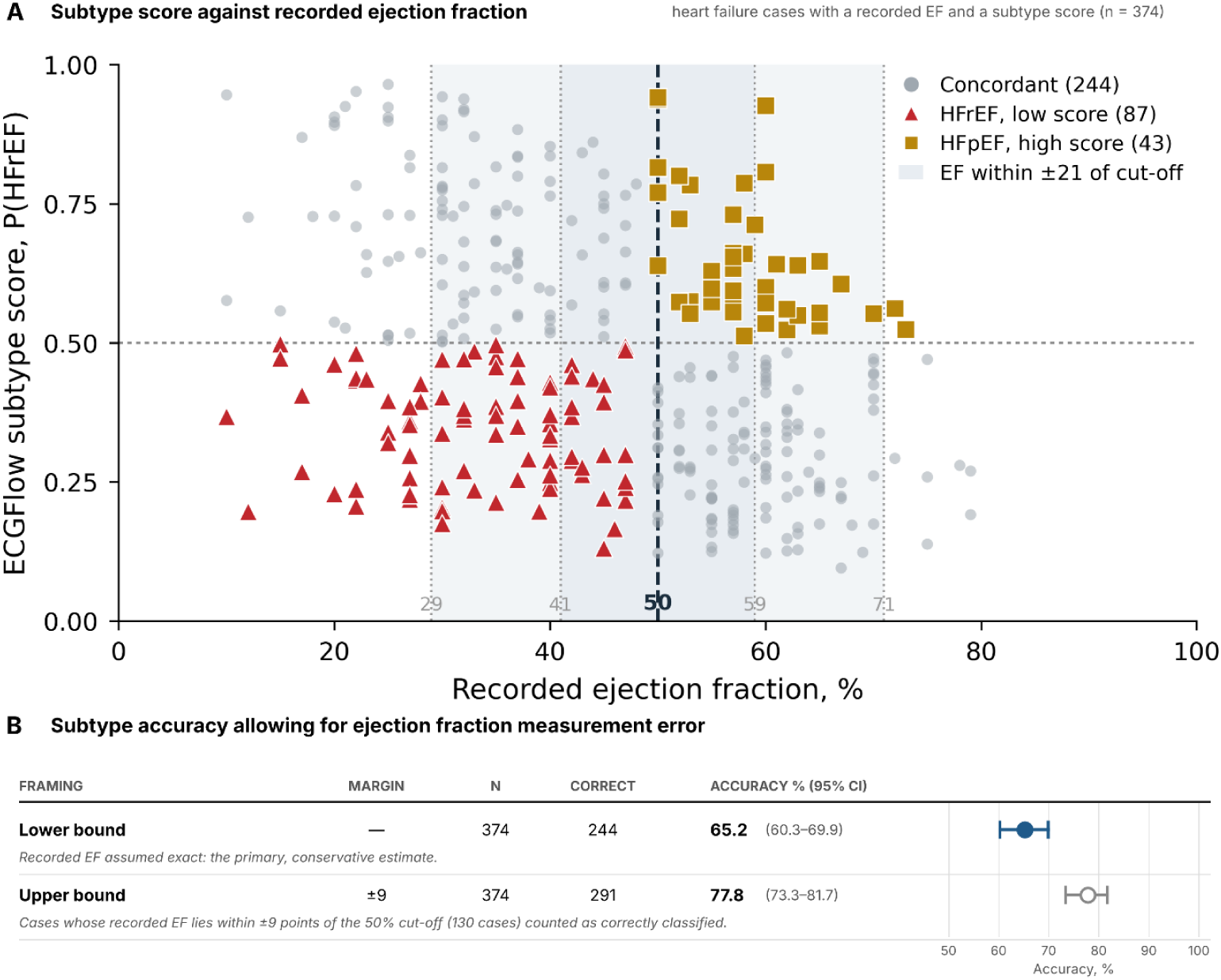
ECG-Flow-HF Subtype Scores and Ejection Fraction Uncertainty at Heart Failure Incidence. Shading in panel A marks recorded ejection fractions within *±*9 percentage points of the 50% cut-off, the range of inter-observer variability reported for echocardiographic EF; within these bands the HFrEF/HFpEF label is itself uncertain. AUC 0.717 (0.666–0.769); Spearman *ρ −*0.381 (P < .001).

### Calibration

Because the model was developed using a 1:5 case–control design, it ranked risk well but systematically overestimated absolute risk in this low-risk community cohort (10-year observed-to-expected ratio 0.10, calibration slope 1.93, integrated calibration index 0.334) (**Figure S5**). After out-of-fold recalibration of the baseline risk and slope within MESA, predicted and observed risks agreed closely at both horizons (observed-to-expected ratio 0.98 at 5 years and 0.95 at 10 years; calibration slope 1.00 and 0.99; integrated calibration index 0.005 and 0.007). (**Table S8)**

### Incremental value over PREVENT-HF

Adding ECG-Flow-HF to recalibrated PREVENT-HF in 5,549 participants with 240 events produced a categorical NRI of 0.321 (95% CI, 0.230 to 0.407), made up of a net gain of 0.287 (0.194 to 0.374) among participants who developed HF and a net gain of 0.034 (0.021 to 0.045) among those who did not (**Table S9**). The AUROC increased from 0.802 to 0.852 (difference 0.050; 95% CI, 0.028 to 0.070). None of the 5,000 permutations of the ECG-Flow-HF score produced an NRI as large as the observed value (P < 0.001).

### Model’s Output Exploration

On the baseline ECG, participants who developed HF within 10 years differed from those who remained free of HF in three main ways (**Figure S6A**): lower T waves in leads I, II and V3–V6 (85 µV lower in the lateral leads, about one third of the T-wave amplitude); a QRS that was more negative in V1–V4 (smaller R waves and deeper S waves) and directed more to the left in the limb leads (taller R wave in lead I, smaller in lead II); and slightly longer intervals (P wave to QRS +8 ms, QRS duration +3 ms and end of the T wave +9 ms). When this pattern was added to the ECGs of HF-free participants, the ECG-Flow-HF predicted risk rose step by step with the size of the pattern: by 8%, 19%, 42% (95% CI 40–44) and 89% (95% CI 86–93) of the case–control difference at one quarter, one half, once and twice its real size (**Figure S6B**). At its real size, the pattern raised the predicted risk in 95% of participants. Most of this response came from the QRS part of the pattern (33%), with smaller contributions from the ST–T part (9%) and the P-wave and PR part (5%). Subtracting the pattern from the ECGs of participants who developed HF lowered their predicted risk by 22%. The response was only partly specific to the HF pattern: reversing its sign lowered the predicted risk (*−*18%), but a pattern of the same size placed in the wrong leads or reversed in time still raised it by 19% and 27%, whereas random noise of 5 µV had almost no effect (2%). When single features were changed (**Figure S6C**), the predicted risk rose with a wider QRS (13%, 27% and 61% for 10, 20 and 40 ms), a smaller T wave (35% when halved and 98% when absent in all leads), a later T wave (37% for 40 ms), a smaller P wave (27% when halved and 65% when absent), a leftward shift of the QRS axis (27% for 40°) and a higher QRS voltage (19% for a 50% increase); a lower QRS voltage had no effect (1%). The response to the T wave came mainly from leads V1–V3 (82% when the T wave was absent in these leads only, compared with 14% for V4–V6 and no increase for leads I and II). For the subtype output, QRS duration was the dominant feature (**Figure S6D**): widening the QRS by 20 and 40 ms moved the output towards HFrEF by 65% and 127% of the difference between HFrEF and HFpEF, and a 40° leftward shift of the QRS axis by 36%. These single-feature changes were larger than the average differences between participants who did and did not develop HF, so they show which features the model is sensitive to, not how much each feature contributes to the risk of an individual.

## Discussion

Current guidelines are moving towards risk-based prevention of HF, an approach that has been used for decades in atherosclerotic cardiovascular disease, where multivariable risk estimators are combined with subclinical imaging biomarkers such as coronary artery calcium. For HF, however, this strategy remains in its early stages. The central aim of this approach is to identify individuals at high risk of future HF before they progress to stage B, so that targeted treatment of their comorbidities can prevent the onset of HF(7). In line with this aim, ECG-Flow-HF showed high discrimination for incident HF in a population free of clinical cardiovascular disease at baseline. Although PREVENT-HF, the currently recommended risk score for HF prediction, was developed using data from MESA, ECG-Flow-HF demonstrated a numerically higher, but not statistically significant, AUC and a significantly higher AUPRC, indicating better overall discriminative performance(8). Notably, it outperformed established laboratory and imaging biomarkers, including NT-proBNP and CMR-derived LVEF, and LVEDV. This finding is clinically relevant because these biomarkers are costly and not widely available. As a result, they are rarely used to assess the general population and are usually reserved for higher-risk individuals and for defining stage B. Beyond conventional risk tools, ECG-Flow-HF also outperformed ECG2HF(18), a publicly available AI-ECG model for incident HF, in a head-to-head comparison on the same dataset. This advantage may be explained by its self-supervised backbone. Unlike models trained from scratch for a single outcome, ECG-Flow-HF was first pretrained on unlabeled ECGs (MIMIC) and then fine-tuned for HF prediction (HEEDB), an approach that previous studies have shown to outperform outcome-specific training(24).

Beyond overall HF risk, ECG-Flow-HF was designed to address a further limitation of previous studies, their focus on a single HF phenotype. Most prior prognostic AI-ECG studies have evaluated models trained to detect reduced LVEF in cross sectional studies, which may be more relevant to HFrEF than to HFpEF(10,17,20). Whether predicting HF phenotype improves prevention and management remains uncertain, and there is currently no consensus supporting subtype-specific prevention strategies(7). Nevertheless, HFpEF and HFrEF differ in their underlying mechanisms and risk-factor profiles; for example, diabetes and obesity are more common in HFpEF than in HFrEF(28). Because current guidelines emphasize targeted treatment of comorbidities(7), anticipating an individual’s likely phenotype could help tailor preventive care. However, predicting phenotype from the ECG faces two main challenges.

First, previous studies have typically compared each phenotype with controls in a one-versus-all design. Because controls greatly outnumber cases, a model that simply separates HF from non-HF can appear to discriminate phenotypes well even when it cannot distinguish HFpEF from HFrEF, which overestimates its phenotypic selectivity(29). Second, the phenotype labels themselves are imperfect. They rely on a single LVEF measurement, which can differ by 9%(26,27) between measurements, and a patient’s phenotype can change over time as LVEF declines or recovers(30–32). To address these challenges, we used a multi-task approach. The model first estimated the risk of incident HF and then, estimated the likelihood of HFpEF versus HFrEF. This design supports targeted evaluation and management of high-risk individuals. Because phenotypes are compared with each other rather than with controls, it also avoids the artificially inflated performance of one-versus-all designs. With this approach, the subtype output achieved an accuracy of approximately 65–78%. This variability reflects the inherent limitations of LVEF measurement. A recent HFA/HFSA/JHFS clinical consensus statement concluded that LVEF has limited reproducibility, and that its diagnostic and prognostic value diminishes above 45%, advocating for a more comprehensive classification that incorporates LVEF trajectory alongside advanced imaging and biomarkers of myocardial structure, metabolism, and function(33). Similarly, the Second Universal Definition of Heart Failure moved away from reliance on specific LVEF cut-offs towards simplified, clinically actionable categories, recognizing that these thresholds are inherently arbitrary and may vary according to sex, age, and ethnicity(9). In this context, AI-ECG-derived biomarkers such as ECG-Flow-HF could potentially support more refined HF phenotyping beyond a single LVEF measurement. However, prospective studies are needed to determine whether such approaches provide clinically meaningful improvements in HF phenotyping and management.

Beyond phenotyping, AI evaluated ECG may also help address an unresolved question in the current staging framework. The AHA scientific statement on HF prevention asks whether a predicted-risk threshold could itself function as a “risk equivalent” within the definition of pre-HF (stage B), prompting natriuretic peptide testing or echocardiography(7). The ECG is well placed to fill this role. Conventional ECG criteria for LV dysfunction have poor sensitivity (typically <50%)(34), whereas natriuretic peptide testing, although sensitive (85–95%), is not suitable for general population screening(35). In our study, ECG-Flow-HF showed higher predictive performance than NT-proBNP and than CMR-derived LVEF, LV mass and LVEDV, which are more reproducible than their echocardiographic equivalents(36). This suggests that an AI based ECG risk threshold could serve as such a risk equivalent, identifying individuals who warrant confirmatory testing, and might eventually act as a marker of pre-HF in its own right. This matters because imaging and laboratory biomarkers are more costly and less accessible, and they are typically obtained only when HF is already suspected. An ECG-based approach may therefore be especially valuable in resource-limited settings, where access to these tests is most constrained. A second clinically important question is how AI evaluated ECG changes the risk classification of existing estimators. When added to PREVENT-HF recalibrated in MESA, ECG-Flow-HF moved a net proportion of 28.7% of participants who went on to develop HF to a higher risk category and a net proportion of 3.4% of those who did not to a lower category, suggesting that it could refine HF risk estimation either as a stand-alone test or alongside PREVENT-HF. Prospective studies are needed to determine whether this reclassification changes management and outcomes.

A further concern raised by several previous AI based ECG studies is whether the risk identified by these models is modifiable(10,11,20). To explore this question, we examined changes in predicted risk among participants with two ECGs obtained approximately 10 years apart. Participants whose ECG-Flow-HF-predicted score decreased over time had fewer than half as many HF events as those whose predicted risk remained stable or increased. In an exploratory analysis, these participants also had smaller increases in blood pressure and urinary albumin levels. Together, these findings suggest that ECG-estimated risk may be dynamic and may respond to improvements in cardiometabolic risk factors. However, they should be regarded as hypothesis-generating. Interventional studies are needed to determine whether comorbidity management can lower ECG-estimated risk, and whether such reductions translate into fewer HF events.

### Limitations

This study has several limitations. First, as an observational study, it cannot establish whether using AI-ECG models for HF risk estimation improves prevention. Further prospective clinical investigation is needed to determine whether risk-guided, targeted management of comorbidities reduces the burden of HF, and whether this approach is cost-effective. A pilot trial, FIT-HF study evaluated an intervention among individuals at high predicted HF risk(37), but similar studies are needed for AI based ECG models, used either alone or in combination with PREVENT-HF. Second, in the Harvard and Emory cohorts, the index date was based on the earliest recorded HF diagnostic code rather than the actual clinical onset, potentially allowing some ECGs obtained after disease onset to be included despite the 2-year blanking period. Although external validation in MESA, a cohort free of symptomatic cardiovascular disease at baseline, partly mitigates this concern, the possibility of undiagnosed or subclinical HF cannot be entirely excluded. Third, our analysis of changes in ECG-estimated risk was exploratory. Because it was based on only two time points, it is susceptible to regression to the mean. Its observational design also cannot show that ECG-estimated risk can be modified through risk-factor control. It should therefore be viewed as a clue for future studies rather than as evidence of modifiability. Fourth, we validated the model in an external population-based cohort in which ECGs were recorded as part of the study protocol rather than for a clinical indication. This reduces the risk of selection bias and supports the model’s use for screening in the general population. However, its performance in specific clinical populations remains unknown. Future studies should evaluate the model in groups such as patients with AF, diabetes, prior myocardial infarction or valvular heart disease. They should also recalibrate it within each population so that it provides accurate absolute risk estimates, not only good discrimination. Fifth, both the internal and external test sets were from the United States. Although the model performed consistently across racial and ethnic groups, its generalizability to European populations and to low- and middle-income countries remains to be established. Finally, our head-to-head comparison was limited to ECG2HF, which, like ECG-Flow-HF, was developed to predict incident HF. Future studies should also compare ECG-Flow-HF with AI based ECG models developed to detect reduced LVEF or average E/e*^′^* ratio.

### Conclusion

In this study, ECG-Flow-HF, an AI model based on a pretrained self-supervised framework, predicted incident HF from a 12-lead ECG alone in a population free of clinical cardiovascular disease at baseline. ECG-Flow-HF demonstrated significantly better discrimination than PREVENT-HF, NT-proBNP, CMR-derived structural and functional measures, and a previously published AI-ECG model. ECG-Flow-HF also improved risk reclassification beyond PREVENT-HF and estimated the likelihood of developing HFpEF versus HFrEF. Changes in ECG-estimated risk over time were associated with subsequent HF events, suggesting that ECG-derived risk may be dynamic. As a low-cost and widely available test, AI based evaluation of ECG could potentially provide a scalable approach to risk-based HF prevention by identifying individuals who may benefit from confirmatory testing and targeted management of modifiable risk factors and comorbidities. Prospective clinical studies are needed to determine whether ECG-guided prevention can reduce the incidence and burden of HF.

## Declarations

### Author contributions

Seyed Reza Mirjalili conceived and designed the study, obtained access to the data, performed the analyses, drafted the manuscript and revised it in response to the co-authors’ comments. Zahra Heidari Meybodi, Wanrong Yang, Koohyar Ahmadzadeh, Kyle Atlas, Yalin Zheng, Nathan D. Wong, Morteza Naghavi, Gregory Y.H. Lip and Rajiv Sankaranarayanan critically reviewed the manuscript and provided comments. All authors approved the final version.

### Code availability

The development record of ECG-Flow-HF (the code for cohort construction, model training and internal validation in HEEDB, and the analysis notebook of the external validation in MESA) is kept in a private GitHub repository: https://github.com/Rezamrj/ECG-Flow-HF-Records. The repository is not public; requests for access can be addressed to the authors.

### Data availability

The datasets supporting the conclusions of this article were obtained from Brain Data Science Platform. https://bdsp.io/content/heedb/5.0/. MESA data can be accessed through dbGaP and the BioData Catalyst platform by submitting an access request. The authors used datasets phs000209.v13.p3, phs003288.v2.p, and phs003703.v1.p1. However, they are not authorized to share the data or provide access to the raw datasets. All analyses were therefore conducted within the secure BioData Catalyst environment.

### Ethics approval and consent to participate

This study was conducted using de-identified data from HEEDB. All patient data are anonymized in compliance with the Health Insurance Portability and Accountability Act (HIPAA) and US federal law. No patient-level identifiers are accessible within HEEDB. In accordance with these conditions, institutional review board (IRB) approval and informed consent were not required.

HEEDB was conducted under IRB protocol number (BIDMC: # 2016P000058, MGH: # 2013P001024, EUH # STUDY00005810), with the MGH, BIDMC and EUH IRBs granting a waiver of consent on the basis that the study involved retrospective analysis of routinely collected clinical data and posed minimal risk to participants. Although direct identifiers were removed, the dataset contains multiple indirect identifiers and sensitive diagnostic information; therefore, the IRBs approved the publication of the dataset in a de-identified form with access restricted by a data usage agreement prohibiting attempts at re-identification.

### Abbreviations

AF, atrial fibrillation or flutter; AHA, American Heart Association; AI, artificial intelligence; AUC, area under the curve; AUPRC, area under the precision–recall curve; AUROC, area under the receiver operating characteristic curve; BMI, body mass index; CI, confidence interval; CMR, cardiac magnetic resonance; ECG, electrocardiogram; eGFR, estimated glomerular filtration rate; HDL-C, high-density lipoprotein cholesterol; HEEDB, Harvard–Emory ECG Database; HF, heart failure; HFpEF, heart failure with preserved ejection fraction; HFrEF, heart failure with reduced ejection fraction; HR, hazard ratio; ICD, International Classification of Diseases; LDL-C, low-density lipoprotein cholesterol; LV, left ventricular; LVEDV, left ventricular end-diastolic volume; LVEF, left ventricular ejection fraction; MESA, Multi-Ethnic Study of Atherosclerosis; NRI, net reclassification improvement; NT-proBNP, N-terminal pro-B-type natriuretic peptide; PREVENT-HF, Predicting Risk of Cardiovascular Disease Events–Heart Failure; SBP, systolic blood pressure; SD, standard deviation.

---

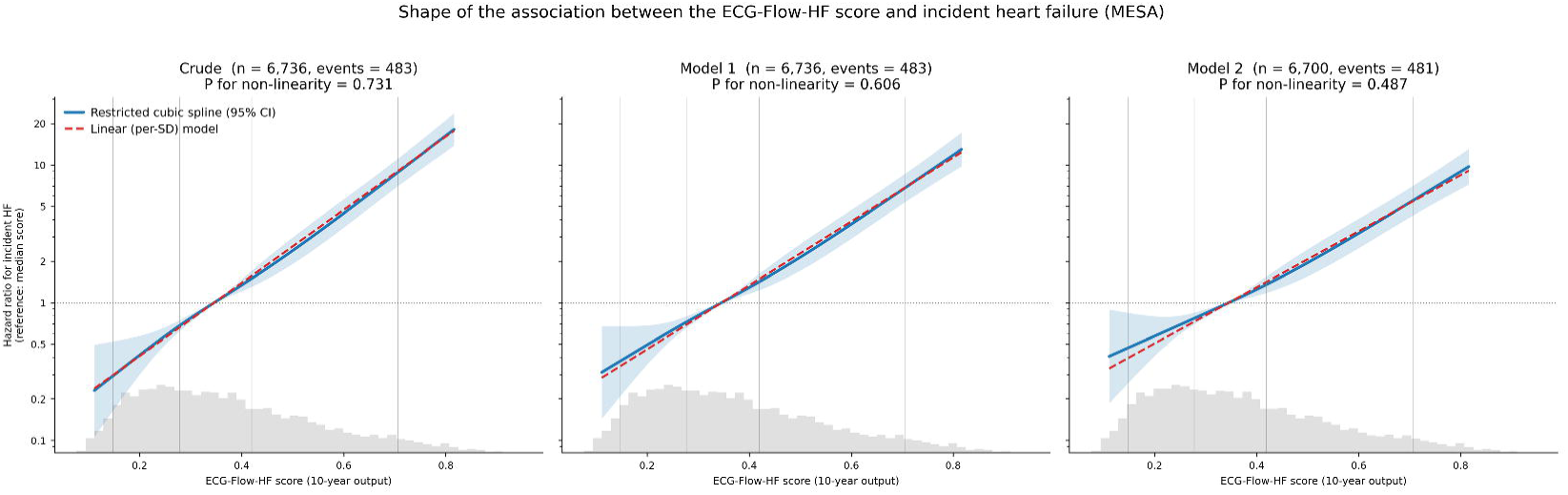

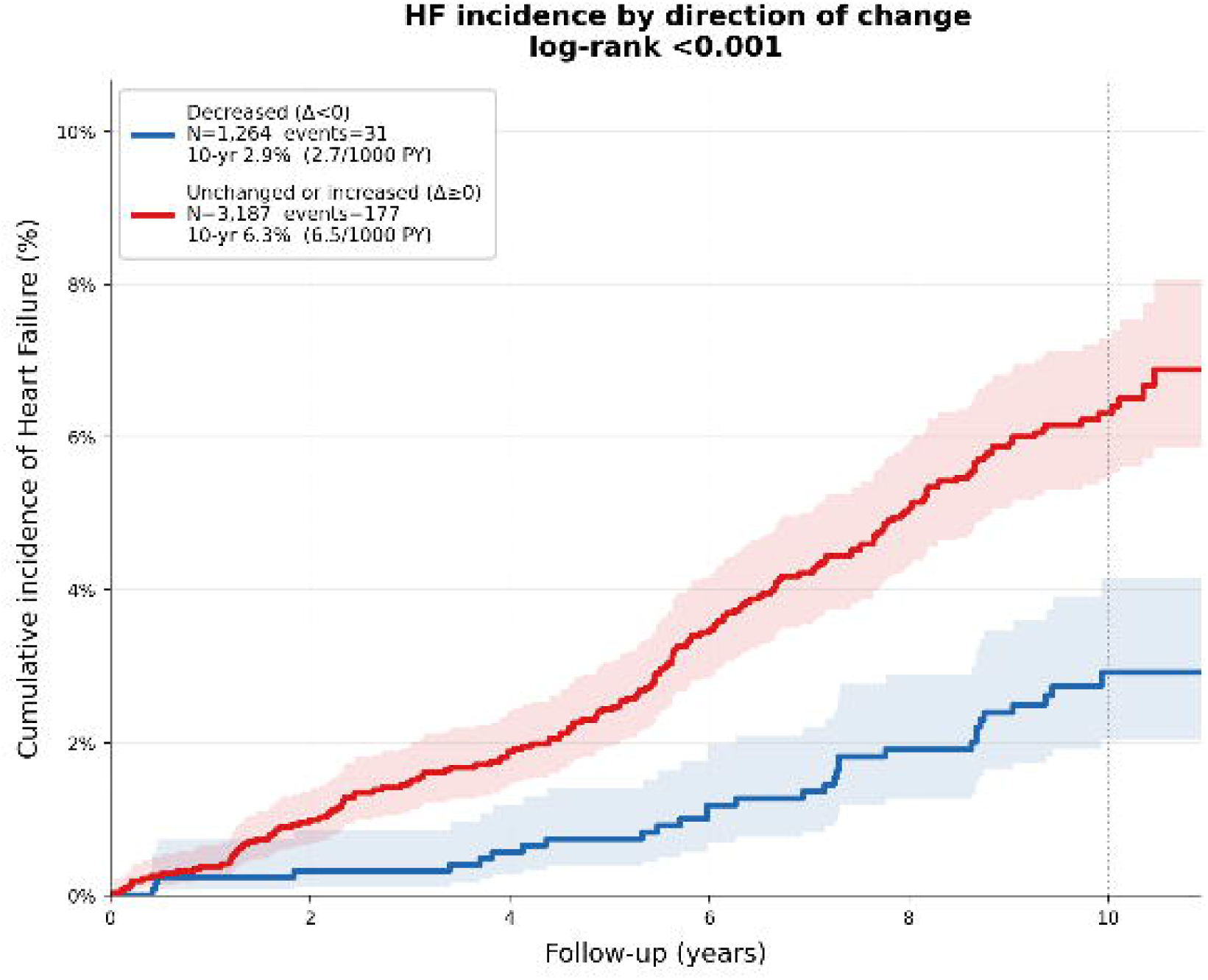

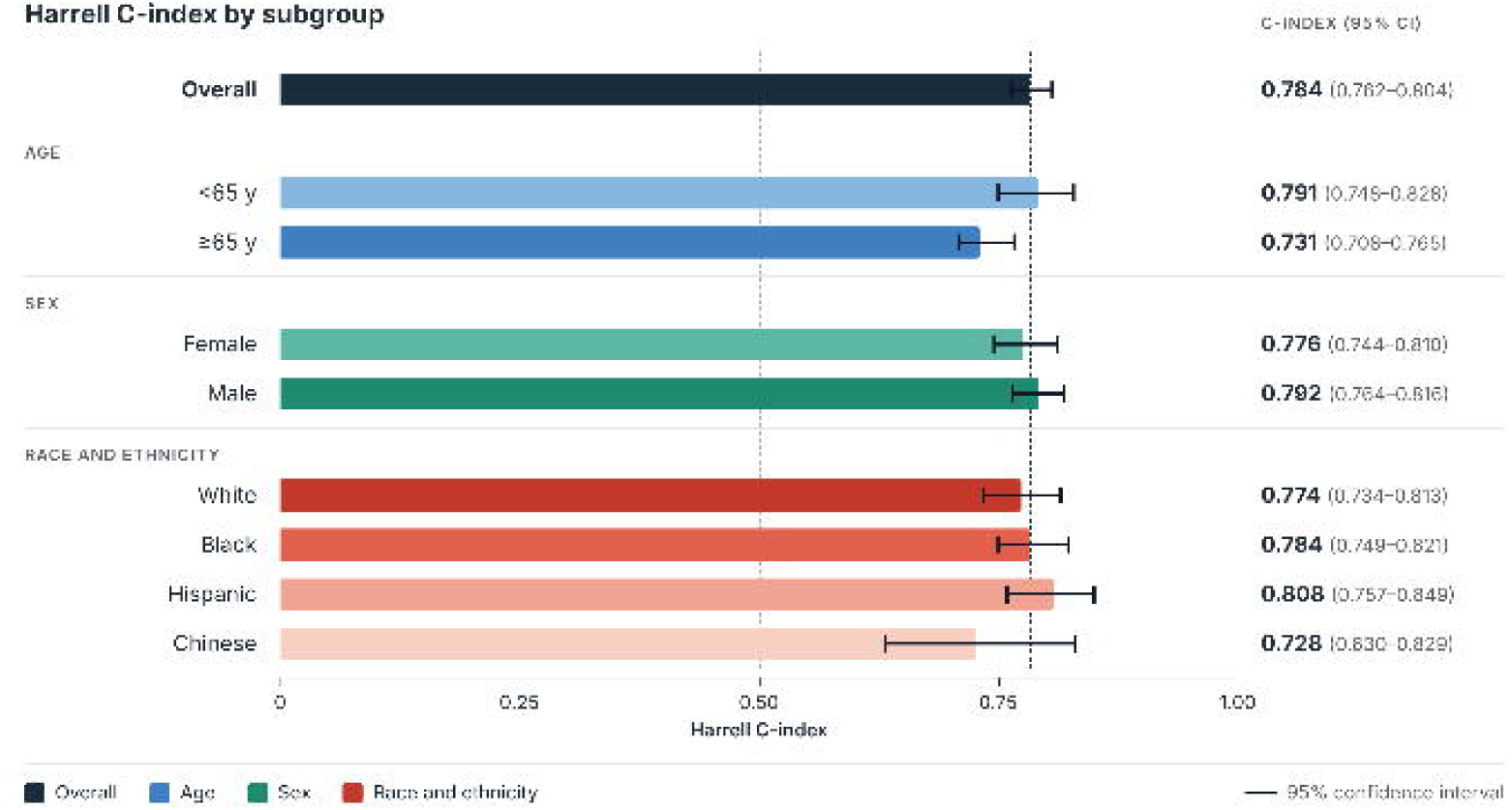

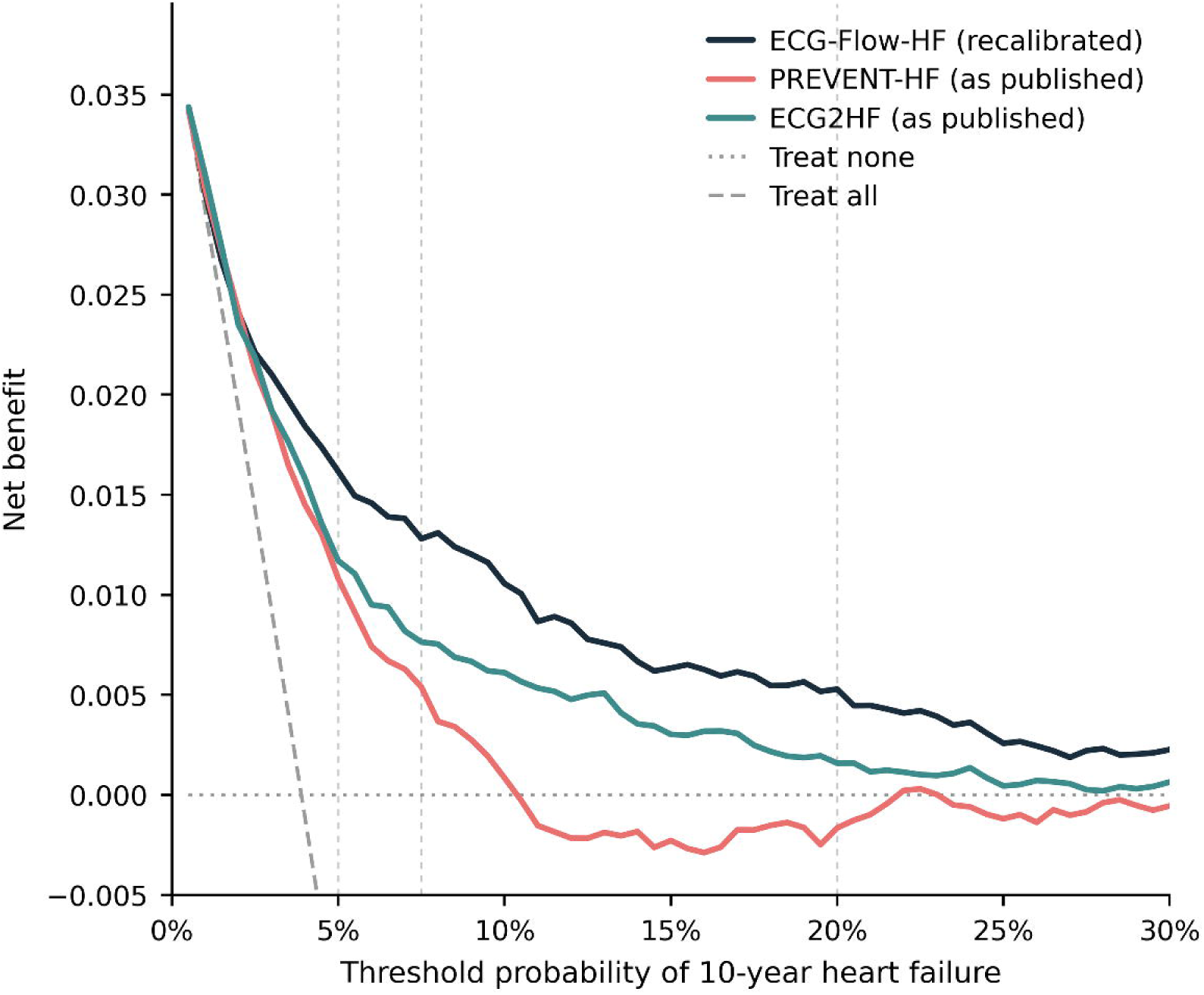

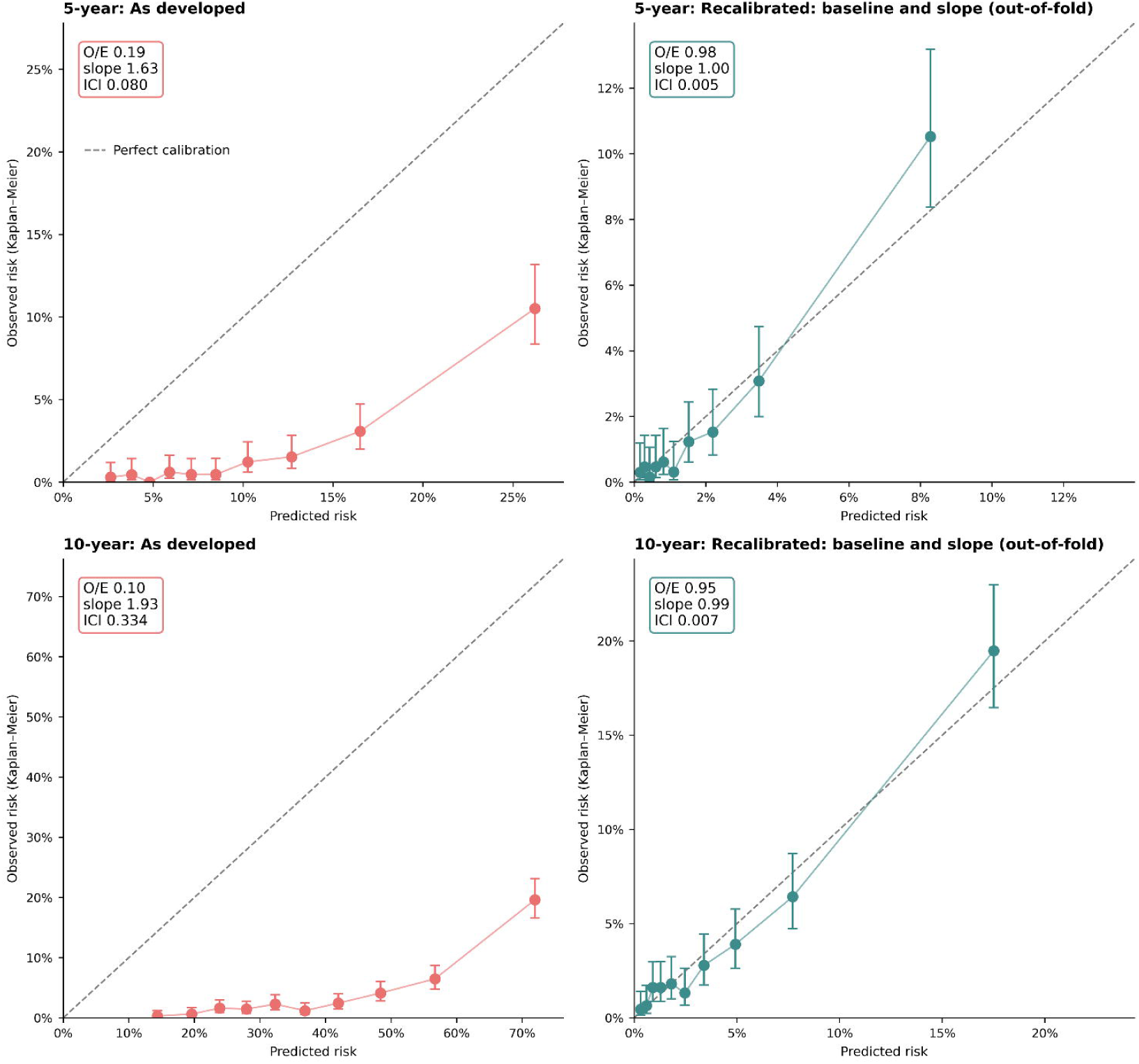

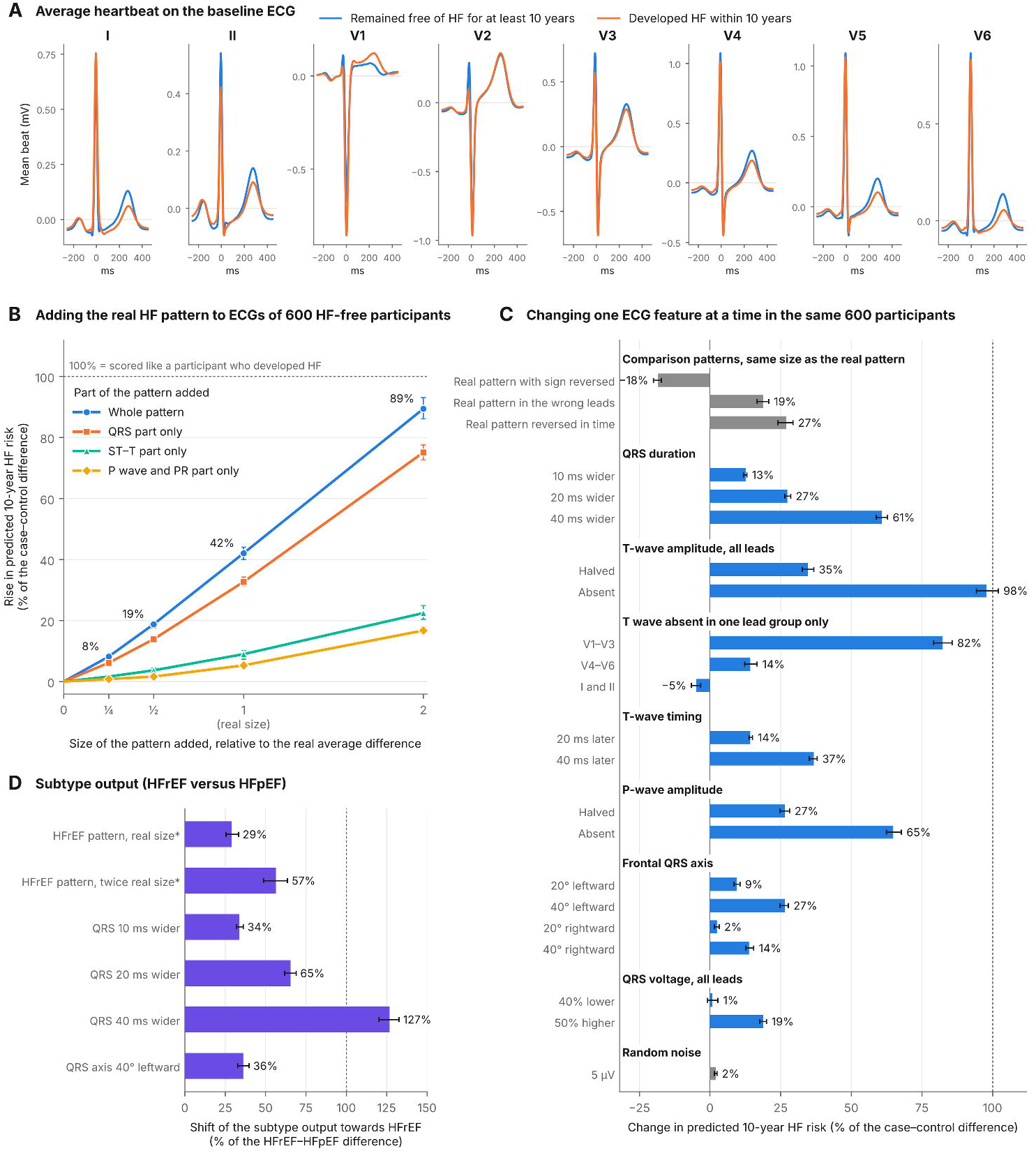

