## Supplementary Materials for "ECG-Flow-HF: Artificial Intelligence Prediction of Heart Failure Incidence Using Electrocardiography"

[1]Institute of Life Course and Medical Sciences, University of Liverpool, Liverpool, United Kingdom
[2]Department of Computer Sciences, University of Liverpool, Liverpool, UK
[3]HeartLung.AI, Houston, TX, 77021, USA
[4]Heart Disease Prevention Program, Mary and Steve Wen Cardiovascular Division, University of California Irvine School of Medicine, CA, 92697, USA
[5]Department of Clinical Medicine, Aalborg University, Aalborg, Denmark
[6]Department of Cardiology, Lipidology and Internal Medicine with Intensive Coronary Care Unit, Medical University of Bialystok, Bialystok, Poland
[7]University Hospitals of Liverpool Group, Liverpool, UK
[*]Joint Senior Authors and Corresponding Authors



Preprint – not peer reviewed
November 30, 2026


### List of Tables



| | | |
|---|---|---|
| S1 | Baseline Characteristics of The Internal Cohort (HEEDB) | 2 |
| S2 | Baseline characteristics of included and excluded MESA participants | 3 |
| S3 | ECG-Flow-HF discrimination in the internal test set | 4 |
| S4 | Hazard ratio for incident heart failure per 1-SD higher ECG-Flow-HF score in MESA after further adjustment for education, health insurance and income | 5 |
| S5 | Effect of inverse probability weighting on the main results in MESA. | 6 |
| S6 | Characteristics by direction of change in ECG-Flow-HF Predicted risk | 7 |
| S7 | Discrimination of ECG-Flow-HF and conventional ECG measures for incident heart failure in MESA | 8 |
| S8 | Calibration and net benefit of the three risk estimators at 10 years in MESA | 9 |
| S9 | Net reclassification improvement on adding ECG-Flow-HF to PREVENT-HF | 10 |



### List of Figures



| | | |
|---|---|---|
| S1 | Shape of the Association between ECG-Flow-HF and Heart Failure Incidence | 11 |
| S2 | Incidence in Heart Failure by Change in Predicted ECG-Flow-HF Score | 12 |
| S3 | ECG-Flow-HF Fairness of Heart Failure Incidence Prediction Across Age, Sex, and Race/Ethnicity Subgroups | 13 |
| S4 | Decision Curves with PREVENT-HF and ECG2HF Used as Published | 14 |
| S5 | ECG-Flow-HF Calibration for Heart Failure Incidence Prediction | 15 |
| S6 | ECG-Flow-HF Output Exploration | 16 |

**Table S1:** Baseline Characteristics of The Internal Cohort (HEEDB)

| Variables | Training | Validation | Test | p value |
|---|---|---|---|---|
| **Demographics** | | | | |
| Patients (n) | 148,603 | 31,842 | 31,847 | - |
| Age, years (mean ± SD) | 65.9 ± 15.4 | 65.9 ± 15.3 | 65.8 ± 15.3 | 0.723 |
| Male (n) (%) | 78,321 (52.7%) | 16,791 (52.7%) | 16,887 (53.0%) | 0.580 |
| White (n) (%) | 115,449 (77.7%) | 24,872 (78.1%) | 24,817 (77.9%) | 0.212 |
| Black (n) (%) | 8,818 (5.9%) | 1,833 (5.8%) | 1,848 (5.8%) | 0.372 |
| Asian (n) (%) | 3,008 (2.0%) | 635 (2.0%) | 653 (2.1%) | 0.881 |
| Other or unknown (n) (%) | 21,328 (14.4%) | 4,502 (14.1%) | 4,529 (14.2%) | 0.557 |
| **ECG record** | | | | |
| ECGs per patient, median [IQR] | 4 [2–5] | 4 [2–5] | 4 [2–5] | 0.479 |
| ECG acquisition year (mean ± SD) | 2012.8 ± 4.4 | 2012.8 ± 4.4 | 2012.8 ± 4.4 | 0.394 |
| Interval from ECG to index date, years, median [IQR] | 4 [3–6] | 4 [3–6] | 4 [3–6] | 0.746 |
| **Heart failure** | | | | |
| HF cases (n) (%) | 24,879 (16.7%) | 5,330 (16.7%) | 5,333 (16.7%) | 1.000 |
| HFrEF label (n) (%)* | 6,422 (25.8%) | 1,404 (26.3%) | 1,358 (25.5%) | 0.576 |
| HFpEF label (n) (%)* | 7,702 (31.0%) | 1,660 (31.1%) | 1,639 (30.7%) | 0.899 |
| No subtype label (n) (%)* | 10,755 (43.2%) | 2,266 (42.5%) | 2,336 (43.8%) | 0.403 |
| **Comorbidities (pre-index)** | | | | |
| Hypertension (n) (%) | 55,938 (37.6%) | 11,976 (37.6%) | 12,200 (38.3%) | 0.074 |
| Type 2 diabetes (n) (%) | 16,764 (11.3%) | 3,559 (11.2%) | 3,570 (11.2%) | 0.835 |
| Coronary artery disease (n) (%) | 25,393 (17.1%) | 5,478 (17.2%) | 5,432 (17.1%) | 0.861 |
| Myocardial infarction (n) (%) | 5,452 (3.7%) | 1,181 (3.7%) | 1,170 (3.7%) | 0.942 |
| Atrial fibrillation/flutter (n) (%) | 15,826 (10.6%) | 3,460 (10.9%) | 3,456 (10.9%) | 0.360 |
| Chronic kidney disease (n) (%) | 10,312 (6.9%) | 2,256 (7.1%) | 2,252 (7.1%) | 0.515 |
| COPD (n) (%) | 5,839 (3.9%) | 1,231 (3.9%) | 1,272 (4.0%) | 0.707 |
| Stroke/TIA (n) (%) | 11,131 (7.5%) | 2,412 (7.6%) | 2,419 (7.6%) | 0.746 |
| Valvular heart disease (n) (%) | 14,876 (10.0%) | 3,231 (10.1%) | 3,175 (10.0%) | 0.716 |
| Aortic stenosis (n) (%) | 7,527 (5.1%) | 1,640 (5.2%) | 1,658 (5.2%) | 0.527 |
| Cardiomyopathy (n) (%) | 3,289 (2.2%) | 739 (2.3%) | 655 (2.1%) | 0.072 |
| Peripheral artery disease (n) (%) | 10,374 (7.0%) | 2,284 (7.2%) | 2,270 (7.1%) | 0.367 |
| Obesity (n) (%) | 15,566 (10.5%) | 3,379 (10.6%) | 3,322 (10.4%) | 0.720 |
| Hyperlipidemia (n) (%) | 48,731 (32.8%) | 10,659 (33.5%) | 10,457 (32.8%) | 0.061 |
| Obstructive sleep apnea (n) (%) | 9,863 (6.6%) | 2,151 (6.8%) | 2,132 (6.7%) | 0.724 |
| Anemia (n) (%) | 17,485 (11.8%) | 3,657 (11.5%) | 3,747 (11.8%) | 0.355 |
| Hypothyroidism (n) (%) | 11,158 (7.5%) | 2,486 (7.8%) | 2,462 (7.7%) | 0.108 |
| AV block (any degree) (n) (%) | 3,102 (2.1%) | 676 (2.1%) | 609 (1.9%) | 0.102 |
| Bundle branch block (n) (%) | 2,880 (1.9%) | 639 (2.0%) | 592 (1.9%) | 0.398 |
| Chronic liver disease (n) (%) | 4,750 (3.2%) | 976 (3.1%) | 1,016 (3.2%) | 0.473 |

* Percentages are of HF cases in each partition. HFrEF and HFpEF labels were assigned from diagnostic codes as described in the Methods; cases coded for both subtypes, for combined heart failure only or for unspecified heart failure only carried no subtype label. P values for the heart failure rows are from the $\chi^2$ test. HF, heart failure; HFpEF, heart failure with preserved ejection fraction; HFrEF, heart failure with reduced ejection fraction.

**Table S2:** Baseline characteristics of included and excluded MESA participants

| Characteristic | Included (n = 6,736) | Excluded (n = 78) | P |
| --- | --- | --- | --- |
| Age, years | 62.1 ± 10.2 | 62.2 ± 9.7 | 0.988 |
| Male sex | 3,180 (47.2%) | 33 (42.3%) | 0.454 |
| White | 2,580 (38.3%) | 42 (53.8%) | 0.007 |
| Chinese American | 801 (11.9%) | 3 (3.8%) | 0.044 |
| Black | 1,869 (27.7%) | 23 (29.5%) | 0.830 |
| Hispanic | 1,486 (22.1%) | 10 (12.8%) | 0.068 |
| BMI, $kg/m^2$ | 28.3 ± 5.4 | 28.5 ± 5.3 | 0.762 |
| Systolic BP, mmHg | 126.6 ± 21.5 | 123.6 ± 20.9 | 0.202 |
| Diabetes | 847 (12.6%) | 12 (15.4%) | 0.576 |
| Current smoker | 880 (13.1%) | 8 (10.3%) | 0.573 |
| Antihypertensive medication | 2,505 (37.2%) | 31 (39.7%) | 0.731 |
| eGFR, mL/min/1.73 $m^2$ | 78.0 ± 16.3 | 77.8 ± 15.6 | 0.871 |
| Total cholesterol, mg/dL | 194.2 ± 35.8 | 192.5 ± 33.9 | 0.673 |
| HDL cholesterol, mg/dL | 51.0 ± 14.8 | 48.5 ± 14.4 | 0.133 |
| Less than high school | 1,214 (18.1%) | 11 (14.7%) | 0.540 |
| Bachelor's degree or higher | 2,370 (35.3%) | 23 (30.7%) | 0.477 |

Values are mean ± SD or n (%). P for included versus excluded participants, from Welch's t test or the chi-square test.

**Table S3:** ECG-Flow-HF discrimination in the internal test set

| **Heart Failure Incidence prediction** | | |
| --- | --- | --- |
| **Metric** | **ECG level** | **Patient level** |
| **Harrell C-index** | 0.713 (0.710–0.715) | 0.707 (0.697–0.715) |
| **AUROC, 5-year** | 0.820 (0.816–0.823) | 0.810 (0.801–0.820) |
| **AUROC, 10-year** | 0.858 (0.853–0.862) | 0.839 (0.826–0.853) |
| **AUROC, 15-year** | 0.872 (0.860–0.882) | 0.842 (0.796–0.885) |
| **Heart Failure Subtype Prediction** | | |
| **Metric** | **ECG level** | **Patient level** |
| **AUROC** | 0.768 (0.763–0.773) | 0.768 (0.751–0.785) |

Values are point estimates with 95% confidence intervals obtained by bootstrap resampling. ECG-level analyses treat every recording as an observation; patient-level analyses use one prediction per participant. The C-index is calculated over the full available follow-up; time-dependent analyses are restricted to participants evaluable at the stated horizon, so the evaluation sample and the event prevalence differ between horizons and between the two levels.

AUROC, area under the receiver operating characteristic curve; ECG, electrocardiogram

**Table S4:** Hazard ratio for incident heart failure per 1-SD higher ECG-Flow-HF score in MESA after further adjustment for education, health insurance and income

| Additional adjustment | Model 1 (n = 6,716; 482 events) | Model 2 (n = 6,681; 480 events) | Model 3 (n = 4,095; 256 events) |
| --- | --- | --- | --- |
| None (model as in the manuscript) | 2.50 (2.27–2.72) | 2.23 (2.02–2.45) | 1.85 (1.59–2.14) |
| + Education (8 categories) | 2.48 (2.26–2.71) | 2.22 (2.02–2.45) | 1.86 (1.61–2.16) |
| + Health insurance (5 types) | 2.48 (2.27–2.72) | 2.22 (2.01–2.45) | 1.84 (1.58–2.13) |
| + Education and health insurance | 2.47 (2.26–2.71) | 2.22 (2.01–2.45) | 1.85 (1.60–2.15) |
| + Education, health insurance and income | 2.48 (2.26–2.72) | 2.23 (2.02–2.46) | 1.86 (1.60–2.16) |

Values are hazard ratios (95% CI) per 1-SD higher score; all $P < 0.001$. Each column uses the same participants in every row. Education: grade 8 or less; grades 9–11; high school/GED; some college; technical school certificate; associate degree; bachelor's degree; graduate or professional school. Income: < $20,000; $20,000–39,999; $40,000–74,999; ≥ $75,000; not reported.

**Table S5:** Effect of inverse probability weighting on the main results in MESA.

| Analysis | Unweighted | Weighted |
| --- | --- | --- |
| **Hazard ratio per 1-SD higher ECG-Flow-HF score (95% CI): inverse probability of selection weights** | | |
| Crude (n = 6,736; 483 events) | 2.85 (2.62–3.10) | 2.85 (2.61–3.11) |
| Model 1 (n = 6,736; 483 events) | 2.50 (2.28–2.73) | 2.50 (2.26–2.76) |
| Model 2 (n = 6,700; 481 events) | 2.23 (2.03–2.46) | 2.23 (2.00–2.49) |
| Model 3 (n = 4,104; 257 events) | 1.85 (1.60–2.15) | 1.85 (1.58–2.17) |
| **10-year AUROC of ECG-Flow-HF (95% CI)** | | |
| Selection weights | 0.816 (0.786–0.846) | 0.816 (0.786–0.843) |
| Censoring weights | 0.816 (0.786–0.846) | 0.813 (0.783–0.841) |
| Selection and censoring weights combined | 0.816 (0.786–0.846) | 0.813 (0.783–0.841) |

Selection weights are stabilized inverse probabilities of inclusion in the analytic cohort among all MESA participants. Weighted hazard ratios use robust standard errors; AUROC CIs from 2,000 bootstrap replicates. The unweighted AUROC is the complete-case estimate (participants censored before 10 years excluded). Model 3: Model 2 plus log-transformed NT-proBNP and left ventricular ejection fraction, mass and end-diastolic volume from cardiac magnetic resonance imaging.

**Table S6:** Characteristics by direction of change in ECG-Flow-HF Predicted risk

| Characteristic | Predicted risk decreased ($\Delta < 0$) (n = 1,264) | Predicted risk increased ($\Delta \geq 0$) (n = 3,187) | P value | Holm-adjusted P value | Missing, n (%) |
| --- | --- | --- | --- | --- | --- |
| **Demographics at Exam 5** | | | | | |
| Participants, n | 1,264 | 3,187 | — | — | — |
| Age, years | 68.67 ± 9.00 | 70.74 ± 9.66 | <0.001 | <0.001 | 0 (0.0) |
| Male sex, n (%) | 543 (43.0) | 1,528 (47.9) | 0.003 | 0.024 | 0 (0.0) |
| **Race and ethnicity** | | | | | |
| White, n (%) | 506 (40.0) | 1,294 (40.6) | 0.752 | 1.000 | 0 (0.0) |
| Chinese American, n (%) | 174 (13.8) | 360 (11.3) | 0.025 | 0.178 | 0 (0.0) |
| Black, non-Hispanic, n (%) | 336 (26.6) | 824 (25.9) | 0.645 | 1.000 | 0 (0.0) |
| Hispanic, n (%) | 248 (19.6) | 709 (22.2) | 0.060 | 0.358 | 0 (0.0) |
| **Change in blood pressure, Exam 1 to Exam 5** | | | | | |
| Systolic blood pressure, mmHg | −3.97 ± 20.43 | 1.29 ± 21.59 | <0.001 | <0.001 | 3 (0.1) |
| Diastolic blood pressure, mmHg | −4.64 ± 10.07 | −3.11 ± 9.86 | <0.001 | <0.001 | 3 (0.1) |
| Pulse pressure, mmHg | 0.66 ± 13.69 | 4.39 ± 15.59 | <0.001 | <0.001 | 3 (0.1) |
| **Change in renal measurements, Exam 1 to Exam 5** | | | | | |
| Urine albumin, mg/dL[a] | 0.00 [−0.30 to 0.40] | 0.10 [−0.23 to 0.70] | <0.001 | <0.001 | 108 (2.4) |
| Urine albumin-to-creatinine ratio, mg/g[a] | 0.50 [−1.40 to 3.71] | 1.17 [−1.10 to 6.43] | <0.001 | <0.001 | 108 (2.4) |
| Urine creatinine, mg/dL | −8.36 ± 75.64 | −10.16 ± 77.79 | 0.483 | 1.000 | 108 (2.4) |
| Estimated GFR, mL/min/1.73 $m^2$ | −10.83 ± 11.33 | −10.79 ± 11.49 | 0.913 | 1.000 | 72 (1.6) |

Participants are grouped by the sign of the change in the ECG-Flow 10-year heart failure score between examinations. Values are mean ± SD, median [IQR], or n (%). Change variables are the Exam 5 value minus the Exam 1 value, so a negative value denotes a fall between examinations. P values compare the two groups by the two-sample t-test, the Mann–Whitney U test or the $\chi^2$ test, and are shown unadjusted and after adjustment for multiple comparisons by the Holm–Bonferroni procedure. Percentages are calculated among participants with non-missing data.

**Table S7:** Discrimination of ECG-Flow-HF and conventional ECG measures for incident heart failure in MESA

| Predictor | Mean ± SD or n (%) | 5-year AUC (95% CI) | 10-year AUC (95% CI) | Harrell's C (95% CI) | 10-year AUC difference vs ECG-Flow-HF (P) |
| --- | --- | --- | --- | --- | --- |
| ECG-Flow-HF 5-year output | | 0.836 (0.792–0.874) | 0.810 (0.779–0.839) | 0.780 (0.758–0.800) | — |
| ECG-Flow-HF 10-year output | | 0.840 (0.797–0.876) | 0.814 (0.784–0.843) | 0.784 (0.762–0.804) | — |
| Conventional ECG model (12 measures)* | | 0.708 (0.651–0.761) | 0.701 (0.664–0.738) | 0.668 (0.644–0.692) | 0.113 (<0.001) |
| QRS duration, ms | 94 ± 14 | 0.623 (0.568–0.677) | 0.612 (0.571–0.649) | 0.590 (0.563–0.617) | 0.202 (<0.001) |
| Cornell voltage, µV | 1265 ± 554 | 0.663 (0.614–0.713) | 0.628 (0.590–0.663) | 0.623 (0.598–0.649) | 0.186 (<0.001) |
| Sokolow–Lyon voltage, µV | 2104 ± 702 | 0.572 (0.508–0.637) | 0.537 (0.496–0.581) | 0.537 (0.506–0.565) | 0.276 (<0.001) |
| PR interval, ms | 166 ± 25 | 0.580 (0.522–0.637) | 0.581 (0.542–0.618) | 0.567 (0.540–0.593) | 0.232 (<0.001) |
| Heart rate, beats/min | 63 ± 10 | 0.538 (0.481–0.593) | 0.575 (0.536–0.613) | 0.545 (0.516–0.572) | 0.239 (<0.001) |
| LVH (Novacode) | 67 (1.0%) | 0.539 (0.514–0.565) | 0.521 (0.508–0.536) | 0.516 (0.507–0.526) | 0.292 (<0.001) |
| LVH (Minnesota code 3-1 or 3-3) | 514 (7.6%) | 0.571 (0.536–0.609) | 0.549 (0.525–0.573) | 0.547 (0.531–0.564) | 0.265 (<0.001) |
| QRS duration ≥ 120 ms | 301 (4.5%) | 0.539 (0.510–0.569) | 0.544 (0.524–0.565) | 0.538 (0.524–0.553) | 0.270 (<0.001) |
| Left axis deviation | 421 (6.2%) | 0.530 (0.503–0.561) | 0.542 (0.520–0.565) | 0.535 (0.520–0.550) | 0.272 (<0.001) |
| Q waves | 118 (1.8%) | 0.505 (0.495–0.510) | 0.505 (0.498–0.510) | 0.505 (0.500–0.509) | 0.309 (<0.001) |
| ST–T abnormality | 407 (6.0%) | 0.578 (0.541–0.617) | 0.557 (0.534–0.581) | 0.545 (0.528–0.561) | 0.257 (<0.001) |
| Abnormal P terminal force in V1 | 1,017 (15.1%) | 0.557 (0.519–0.598) | 0.556 (0.530–0.584) | 0.548 (0.530–0.567) | 0.258 (<0.001) |
| Heart-rate variability (log SDNN)† | 2.94 ± 0.62 | 0.587 (0.524–0.645) | 0.587 (0.542–0.633) | 0.581 (0.551–0.611) | 0.221 (<0.001) |

Analyses included the 6,692 participants with all conventional ECG measures (478 heart failure events during follow-up); after exclusion of participants censored before the horizon, the 5-year analysis included 6,176 participants (117 events) and the 10-year analysis 5,535 participants (237 events). *Cox model containing the 12 measures listed below it (all except SDNN), fitted with 5-fold cross-validation so that its performance is not optimistic; ECG-Flow-HF was applied as a fixed, externally developed model. †Available in 6,295 participants. Each conventional measure is oriented in the direction of its association with HF. Difference: ECG-Flow-HF 10-year output minus predictor, DeLong test. Definitions: Cornell voltage, R in aVL + S in V3; Sokolow–Lyon voltage, S in V1 + the larger of R in V5 or V6; left axis deviation, QRS axis ≤ −30°; Q waves, Q duration ≥ 40 ms in at least two contiguous leads; ST–T abnormality, T-wave inversion ≥ 100 µV in I, II or V2–V6 or ST depression ≥ 50 µV 60 ms after the J point; abnormal P terminal force in V1, ≥ 4,000 µV · ms.

**Table S8:** Calibration and net benefit of the three risk estimators at 10 years in MESA

**A. Calibration at 10 years**

| Estimator | Mean predicted risk | O/E | Calibration slope (95% CI) | ICI | Top tenth: predicted risk | Top tenth: observed risk (95% CI) |
| --- | --- | --- | --- | --- | --- | --- |
| ECG-Flow-HF, as developed | 37.4% | 0.10 | 1.94 (1.77–2.10) | 0.333 | 71.9% | 20.0% (16.9–23.5) |
| ECG-Flow-HF, recalibrated | 4.1% | 0.95 | 1.00 (0.91–1.08) | 0.008 | 17.6% | 19.8% (16.7–23.3) |
| PREVENT-HF, as published | 6.9% | 0.56 | 1.08 (0.98–1.19) | 0.028 | 21.9% | 14.4% (11.6–17.7) |
| PREVENT-HF, recalibrated | 4.1% | 0.94 | 0.99 (0.89–1.09) | 0.004 | 14.3% | 14.3% (11.6–17.6) |
| ECG2HF, as published | 4.7% | 0.82 | 0.76 (0.69–0.84) | 0.011 | 21.1% | 16.0% (13.2–19.2) |
| ECG2HF, recalibrated | 4.0% | 0.96 | 0.99 (0.89–1.09) | 0.006 | 14.3% | 16.2% (13.4–19.4) |

**B. Net benefit with all three estimators recalibrated in MESA (main analysis)**

| Threshold | ECG-Flow-HF (95% CI) | PREVENT-HF (95% CI) | ECG2HF (95% CI) | ECG-Flow-HF minus PREVENT-HF (95% CI) | ECG-Flow-HF minus ECG2HF (95% CI) | Treat all |
| --- | --- | --- | --- | --- | --- | --- |
| 5% | 0.0162 (0.0123 to 0.0204) | 0.0147 (0.0099 to 0.0192) | 0.0120 (0.0083 to 0.0162) | 0.0015 (−0.0017 to 0.0042) | 0.0042 (0.0017 to 0.0067) | −0.0117 |
| 7.5% | 0.0128 (0.0090 to 0.0165) | 0.0076 (0.0034 to 0.0115) | 0.0087 (0.0053 to 0.0122) | 0.0052 (0.0017 to 0.0084) | 0.0041 (0.0017 to 0.0066) | −0.0390 |
| 10% | 0.0106 (0.0070 to 0.0140) | 0.0044 (0.0011 to 0.0078) | 0.0067 (0.0039 to 0.0101) | 0.0061 (0.0026 to 0.0094) | 0.0039 (0.0013 to 0.0064) | −0.0679 |
| 15% | 0.0063 (0.0035 to 0.0097) | 0.0025 (0.0003 to 0.0048) | 0.0037 (0.0016 to 0.0063) | 0.0039 (0.0005 to 0.0071) | 0.0026 (0.0002 to 0.0051) | −0.1307 |
| 20% | 0.0053 (0.0026 to 0.0084) | 0.0002 (−0.0009 to 0.0016) | 0.0017 (0.0000 to 0.0036) | 0.0051 (0.0021 to 0.0085) | 0.0036 (0.0011 to 0.0064) | −0.2014 |

**C. Net benefit with PREVENT-HF and ECG2HF used as published (sensitivity analysis)**

| Threshold | ECG-Flow-HF (95% CI) | PREVENT-HF (95% CI) | ECG2HF (95% CI) | ECG-Flow-HF minus PREVENT-HF (95% CI) | ECG-Flow-HF minus ECG2HF (95% CI) | Treat all |
| --- | --- | --- | --- | --- | --- | --- |
| 5% | 0.0162 (0.0123 to 0.0204) | 0.0108 (0.0062 to 0.0154) | 0.0117 (0.0079 to 0.0161) | 0.0054 (0.0026 to 0.0080) | 0.0045 (0.0020 to 0.0069) | −0.0117 |
| 7.5% | 0.0128 (0.0090 to 0.0165) | 0.0054 (0.0006 to 0.0101) | 0.0076 (0.0041 to 0.0115) | 0.0074 (0.0042 to 0.0106) | 0.0052 (0.0025 to 0.0078) | −0.0390 |
| 10% | 0.0106 (0.0070 to 0.0140) | 0.0008 (−0.0037 to 0.0054) | 0.0061 (0.0026 to 0.0097) | 0.0097 (0.0056 to 0.0135) | 0.0045 (0.0022 to 0.0070) | −0.0679 |
| 15% | 0.0063 (0.0035 to 0.0097) | −0.0023 (−0.0062 to 0.0017) | 0.0030 (0.0000 to 0.0064) | 0.0086 (0.0044 to 0.0125) | 0.0033 (0.0007 to 0.0059) | −0.1307 |
| 20% | 0.0053 (0.0026 to 0.0084) | −0.0017 (−0.0046 to 0.0014) | 0.0016 (−0.0009 to 0.0045) | 0.0069 (0.0035 to 0.0105) | 0.0037 (0.0012 to 0.0065) | −0.2014 |

Analyses included the 6,706 participants with all three estimators (481 heart failure events; Kaplan–Meier 10-year incidence 3.9%). Recalibration re-estimated the baseline risk and the calibration slope of each estimator in MESA; all recalibrated risks are out-of-fold predictions from five-fold cross-validation. O/E is the ratio of observed (Kaplan–Meier) to mean predicted 10-year risk. Net benefit is the proportion of true positives minus the proportion of false positives weighted by the odds of the threshold; 95% confidence intervals are from 500 bootstrap resamples of participants. CI, confidence interval; ICI, integrated calibration index.

**Table S9:** Net reclassification improvement on adding ECG-Flow-HF to PREVENT-HF

| Measure | Overall<br>(N = 5,549) | Participants with incident heart failure<br>(n = 240) | Participants without incident heart failure<br>(n = 5,309) |
| --- | --- | --- | --- |
| **Reclassification** | | | |
| Participants analyzed, n | 5,549 | 240 | 5,309 |
| Reclassified to a different risk category, n (%) | 1,267 (22.8%) | 137 (57.1%) | 1,130 (21.3%) |
| Reclassified upward, n (%) | 579 (10.4%) | 103 (42.9%) | 476 (9.0%) |
| Reclassified downward, n (%) | 688 (12.4%) | 34 (14.2%) | 654 (12.3%) |
| **Net reclassification improvement** | | | |
| **Total NRI (95% CI)** | **0.321 (0.230 to 0.407)** | — | — |
| Event component (95% CI) | — | 0.287 (0.194 to 0.374) | — |
| Non-event component (95% CI) | — | — | 0.034 (0.021 to 0.045) |
| P value | $<0.001$ | $<0.001$ | $<0.001$ |

The categorical net reclassification improvement (NRI) compares risk categories assigned by PREVENT-HF recalibrated in MESA with those assigned by a model combining PREVENT-HF and ECG-Flow-HF that was fitted in MESA in the same way; both risks are out-of-fold predictions from five-fold cross-validation. The event component is the net proportion of participants who developed heart failure and moved to a higher risk category; the non-event component is the net proportion of participants who did not develop heart failure and moved to a lower category. The two components are proportions of their respective groups; the total NRI is the sum of the two proportions and is not a percentage. Confidence intervals were obtained from 1,000 bootstrap resamples. The P value for the total NRI is from 5,000 permutations of the ECG-Flow-HF score; the P values for the two components are from z tests. When all 6,706 participants were included and censoring was handled with the Kaplan–Meier method, the total NRI was 0.330.

CI, confidence interval; NRI, net reclassification improvement.

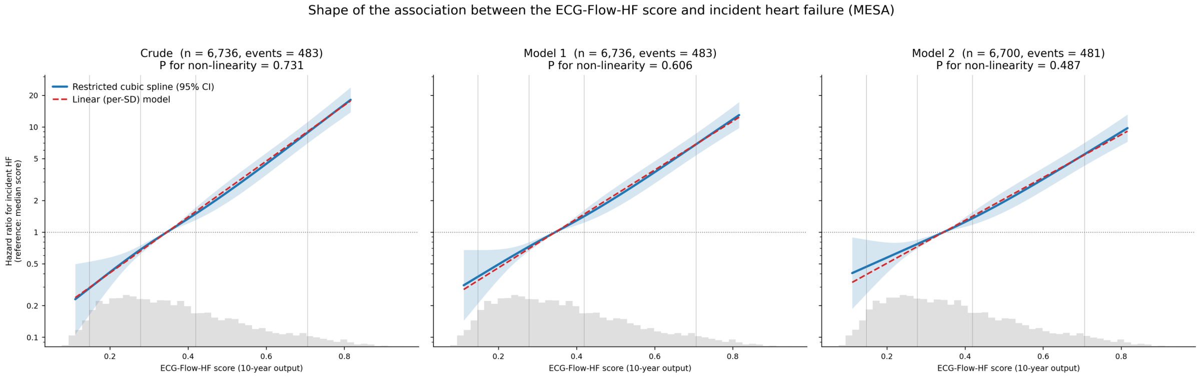



**Figure S1:** Shape of the Association between ECG-Flow-HF and Heart Failure Incidence

Hazard ratio for incident heart failure across the range of the ECG-Flow-HF 10-year score in MESA (reference: median score), unadjusted and in Models 1 and 2. Blue line and band: restricted cubic spline (four knots, vertical grey lines) with 95% confidence interval; red dashed line: linear (per-SD) model; grey histogram: distribution of the score. P values are from likelihood-ratio tests of the non-linear spline terms against the linear term.

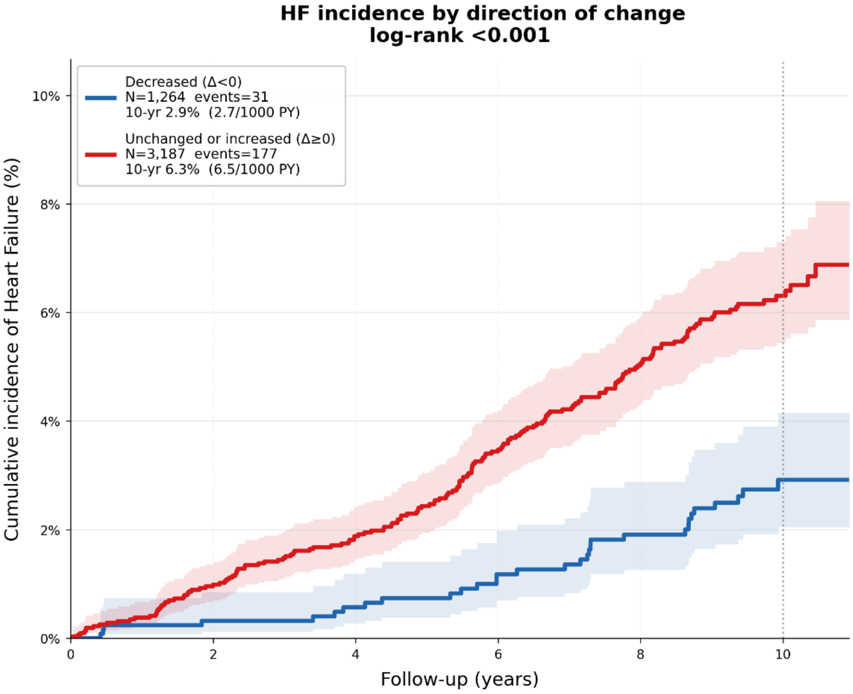


**Figure S2:** Incidence in Heart Failure by Change in Predicted ECG-Flow-HF Score

Kaplan–Meier cumulative incidence of heart failure after Examination 5 in the 4,451 participants with an ECG at both examinations, grouped by the direction of change in the ECG-Flow-HF 10-year score between Examination 1 and Examination 5. The score decreased in 1,264 participants ($\Delta < 0$; 31 events; 2.7 per 1,000 person-years) and was unchanged or increased in 3,187 ($\Delta \geq 0$; 177 events; 6.5 per 1,000 person-years). Follow-up starts at Examination 5. Shaded areas are 95% confidence intervals, and the dotted vertical line marks 10 years, where the cumulative incidence was 2.9% and 6.3%, respectively. The two groups were compared with the log-rank test ($P < 0.001$). HF, heart failure; PY, person-years.

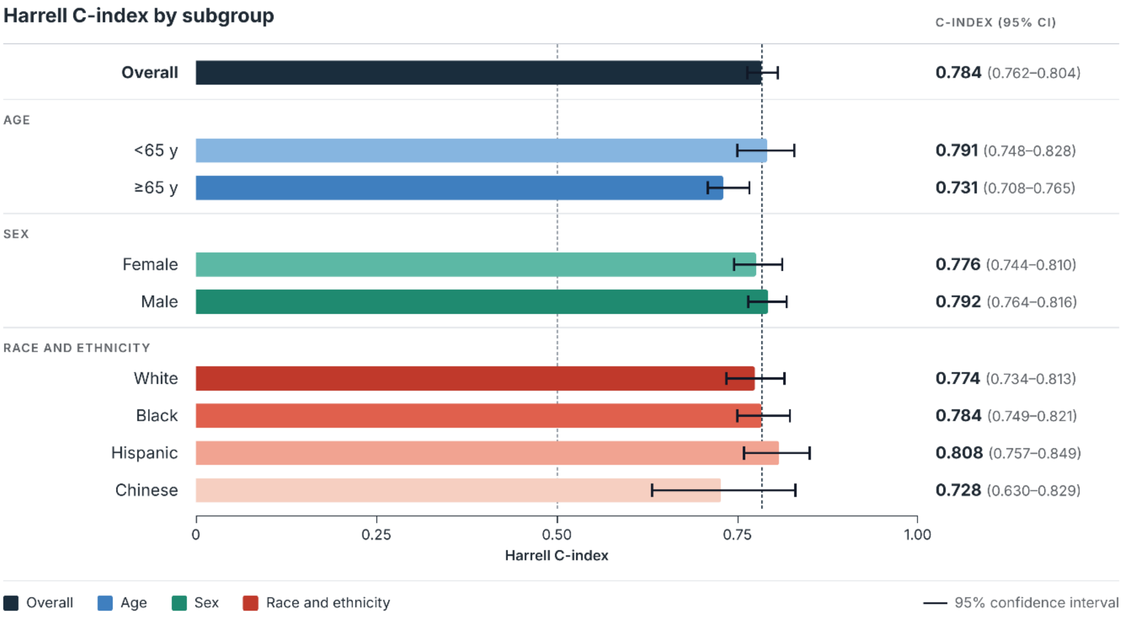


**Figure S3:** ECG-Flow-HF Fairness of Heart Failure Incidence Prediction Across Age, Sex, and Race/Ethnicity Subgroups

Bars show Harrell's C-index of the ECG-Flow-HF 10-year score for incident heart failure over the full follow-up, with 95% bootstrap confidence intervals. The model was evaluated as a single continuous risk score; bars are ordered within each subgroup heading and no adjustment was applied. The vertical dashed line at 0.50 indicates chance discrimination and the second dashed line marks the overall estimate for reference.

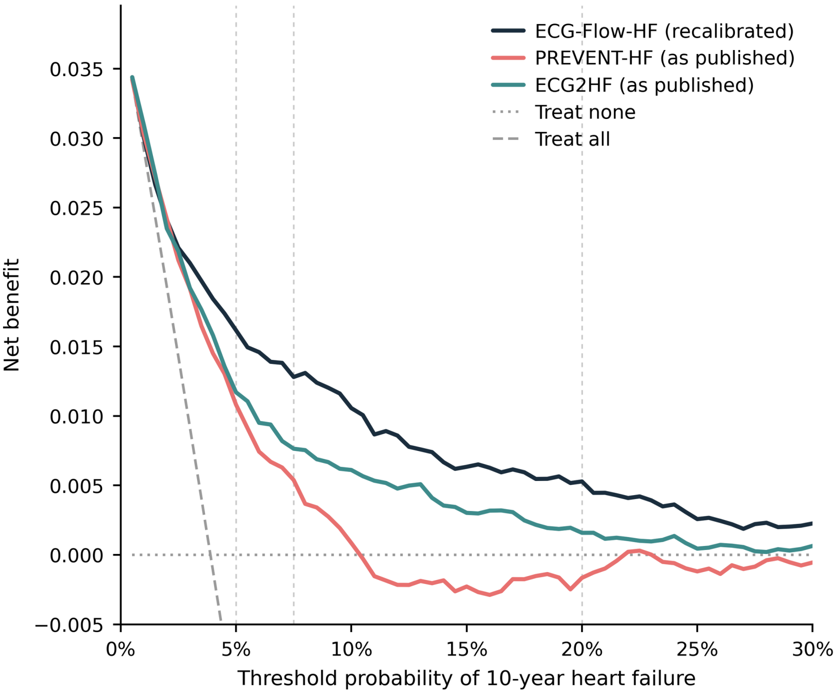


**Figure S4:** Decision Curves with PREVENT-HF and ECG2HF Used as Published

Decision curves at 10 years in the 6,706 MESA participants with all three estimators (Kaplan–Meier 10-year incidence of heart failure 3.9%). ECG-Flow-HF was recalibrated in MESA (baseline risk and slope re-estimated; out-of-fold predictions); PREVENT-HF and ECG2HF were used as published. Net benefit is plotted against the threshold probability; dashed and dotted grey lines show the treat-all and treat-none strategies, and vertical lines mark the 5%, 7.5% and 20% thresholds.

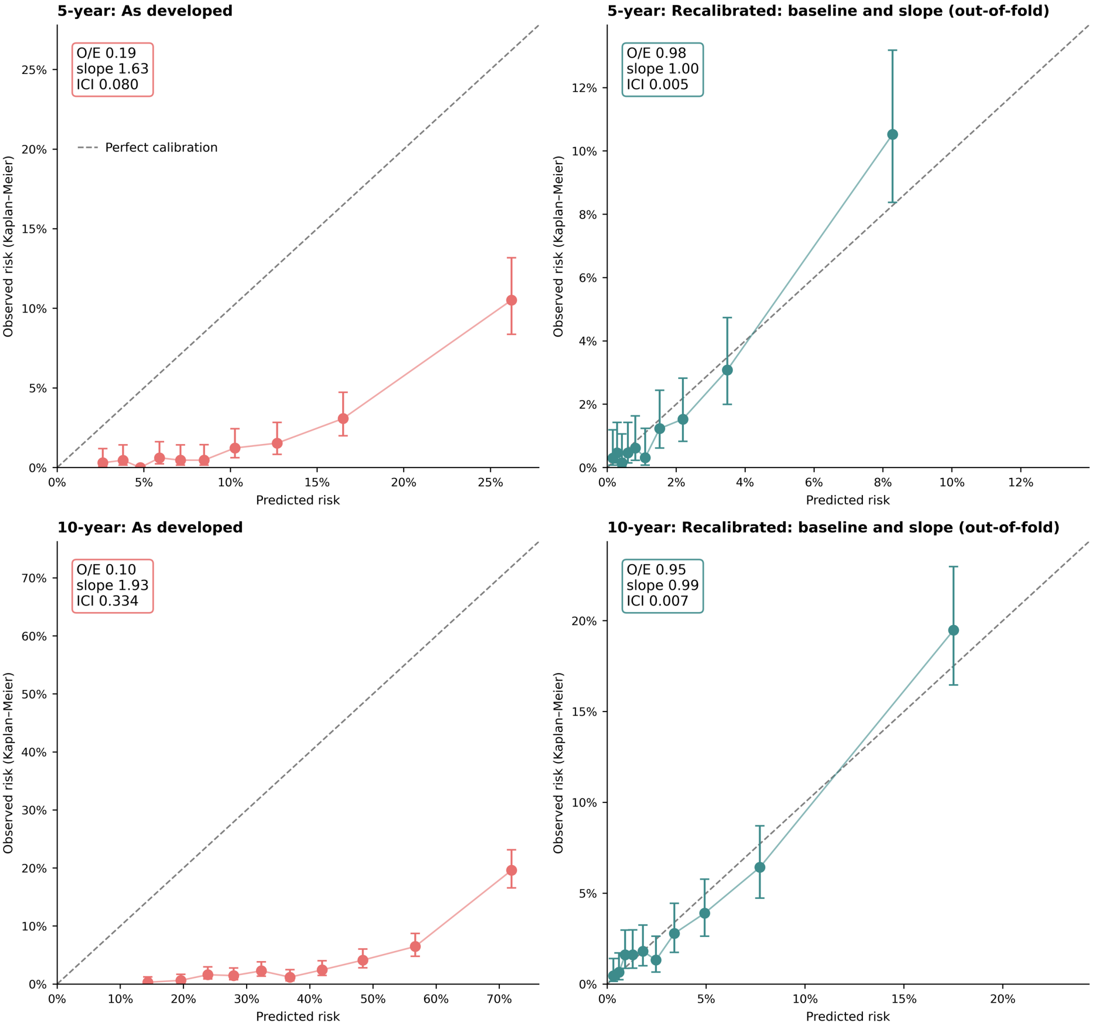


**Figure S5:** ECG-Flow-HF Calibration for Heart Failure Incidence Prediction

Observed risk of heart failure at 5 years (top row) and 10 years (bottom row) against predicted risk in MESA (6,736 participants). Points are tenths of predicted risk; observed risk is the Kaplan–Meier estimate with its 95% confidence interval, and the dashed diagonal indicates perfect calibration. Left, the model as developed. Right, after recalibration in MESA, in which the baseline risk and the calibration slope were re-estimated; recalibrated predictions are out-of-fold (five-fold cross-validation). O/E, ratio of observed to expected risk; ICI, integrated calibration index.

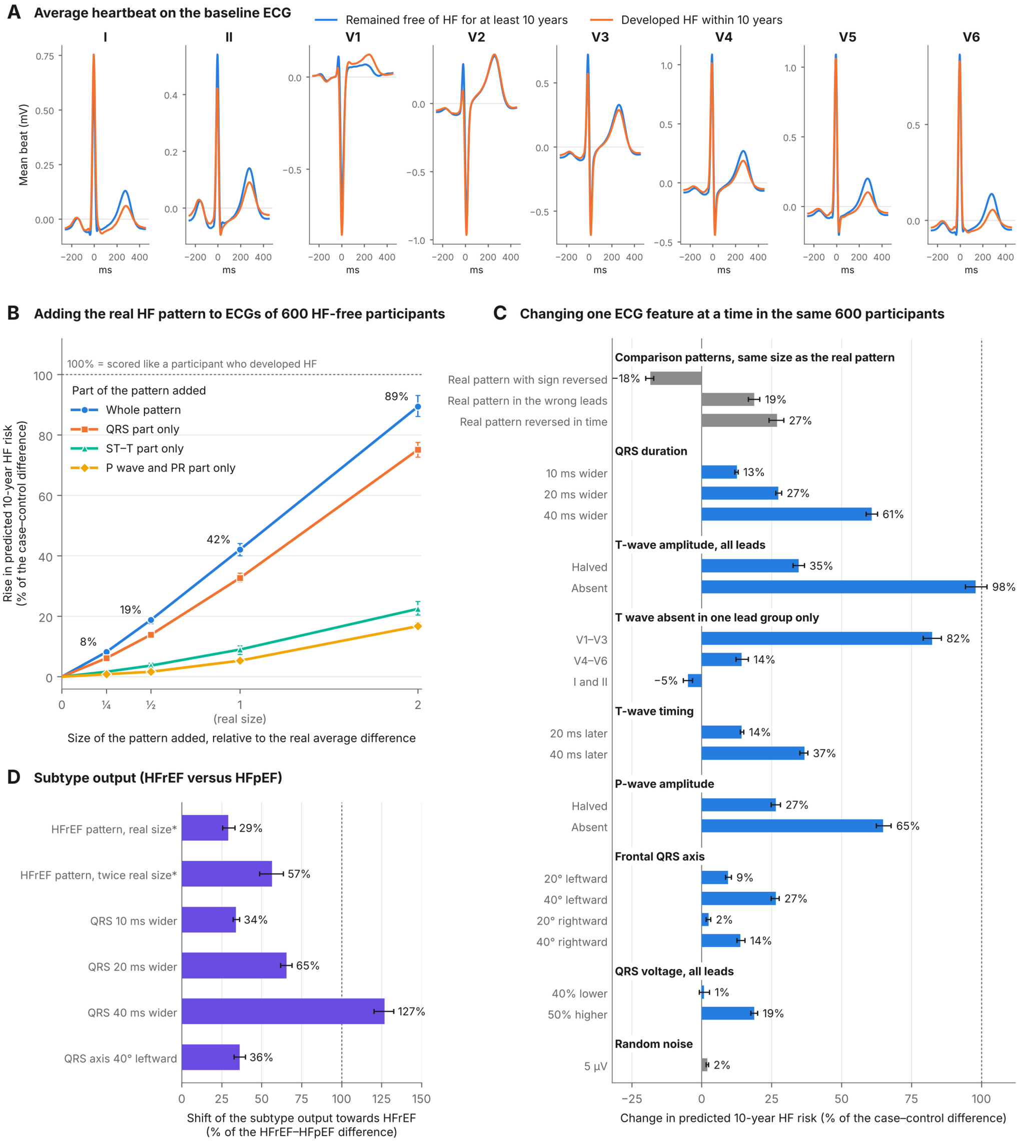


**Figure S6:** ECG-Flow-HF Output Exploration

(A) Average heartbeat on the baseline ECG of participants who developed HF within 10 years and of those who remained free of HF for at least 10 years; time is in milliseconds from the center of the QRS. (B) Rise in predicted 10-year HF risk when the average difference between the two groups (the HF pattern, adjusted for age and sex) was added to every beat of the ECGs of 600 randomly selected HF-free participants, at increasing size, as a whole and separately for its QRS ($-60$ to $+60$ ms), ST–T ($+80$ to $+450$ ms) and P-wave and PR ($-250$ to $-80$ ms) parts. (C) Change in predicted risk in the same 600 ECGs after adding comparison patterns of the same size as the HF pattern, after changing one feature at a time, and after adding random noise (0.5–40 Hz). T-wave amplitude was changed by scaling the ST segment and T wave (100 to 420 ms after the center of the QRS) relative to the level of the PR segment, and the QRS axis by rotating the QRS in the frontal plane (leads I and II). (D) Shift of the subtype output towards HFrEF. *The average difference between participants with HFrEF and HFpEF was added to the ECGs of participants with HFpEF; the other bars show single-feature changes in all participants with HF and a recorded LVEF. In B and C, values are percentages of the difference in mean predicted 10-year risk between the participants who developed HF and the HF-free participants; in D, percentages of the difference in mean predicted HFrEF-phenotype probability between participants with HFrEF and HFpEF. Symbols and bars are means and error bars are 95% confidence intervals. HF, heart failure; HFpEF, heart failure with preserved ejection fraction; HFrEF, heart failure with reduced ejection fraction; LVEF, left ventricular ejection fraction.
